# Dissecting complex distributional genetic effects with the Genomic Method of Quantiles

**DOI:** 10.64898/2026.12.03.26369567

**Authors:** Fergus Hamilton, Guillaume Butler-Laporte, Fernando Pires Hartwig, Gibran Hemani, Kate Tilling, George Davey Smith, Michel G Nivard

## Abstract

Genome-wide association studies (GWAS) have mapped thousands of loci for human traits, yet almost all estimate only how each allele shifts a trait’s mean. That single average merges distinct biological processes, including unmeasured infection or disease, gene–environment and gene–sex interactions, drug treatment, and dominance, whose signatures lie across the phenotype distribution. Interpreting distributional effects has also been blocked by phenotype scale, because transformations change effects on the mean (shift) to effects on the variance (spread). Here we introduce the Genomic Method of Quantiles (G-MoQ), a fast quantile-GWAS framework that fits arbitrary mechanistic models from one scan and extracts principal components that are invariant to any strictly monotonic transformation. In UK Biobank, G-MoQ recovers sex-specific testosterone genetics blind to sex even under heavy overlap, and separates polyomavirus susceptibility (*HLA*) from antibody level (*FUT2*) without assay cutoffs. Across 21 trait analyses, five (including height and IGF-1) are effectively one-dimensional, 15 are irreducibly two-dimensional and one is three-dimensional, ruling out scale artefacts. Blind to modifiers, these second dimensions separate recorded liver disease and adiposity interaction in ALT (*PNPLA3*, *TM6SF2*), sex interaction in urate (*SLC2A9*), smoking-dependent lung function (*CHRNA3/CHRNA5*), cholesterol-lowering medication effects in LDL, and recessive *UGT1A1* effects in bilirubin. In HbA1c, a third dimension reveals an unmeasured diabetes state (*TCF7L2*, *HLA-DOB*, *CDKAL1*) via a blind mixture model. G-MoQ provides a scale-free framework for dissecting complex genetic mechanisms and latent biological states directly from quantitative traits.

---

GWAS has uncovered novel biology,^1^ aided in understanding human development,^2^ and facilitated identification of novel drug targets.^3,4^ Despite the biological complexity of genotype to phenotype relationships, almost all GWAS test whether each copy of an allele of a single nucleotide polymorphism (SNP) changes the mean of the phenotype (or, for a binary trait, its log-odds) by a fixed amount: mean-regression GWAS. While this model has proven successful as a means of establishing an effect of genotype on phenotype, it does not offer the ability to interrogate the nature of that relationship.

For many phenotypes, the important biological effects of some genetic variants may not be captured in this model. For example, sex hormone levels differ greatly by biological sex, with testosterone levels in the whole population having a bimodal distribution, where the male and female distributions barely overlap. A linear mean regression of testosterone on levels of one genetic variant, which correctly estimates the average effect across both sexes, combines the two sex-specific effects into a single weighted average. Where these effects differ, as they do for testosterone, this average describes neither sex and is a relatively meaningless parameter. In the case of testosterone, one can recover the true biological process by running a sex-stratified GWAS, but for many phenotypes the factor that splits the distribution is unmeasured or unknown, as for example, serostatus for antibody levels, and if a variant’s effects differ between the subgroups, a single estimate cannot separate them.

Beyond such mixture phenotypes, in which the population is made up of subgroups with different phenotype distributions, GxG^5^ or GxE^6–8^ interactions can introduce a relation between genotype and phenotypic variance (variance QTL, vQTL).^9,10^ Effects may also be proportional, with each allele multiplying the phenotype by a constant factor, so that the effect in absolute units grows with the trait value. Whether such an effect looks constant across the distribution then depends on how the phenotype is transformed before analysis: it may be constant after a log transformation, but not on the untransformed phenotype.^11^ Also, many phenotypes have censoring or missingness (e.g. limit of detection effects in assays), and mean-regression GWAS either drops these or imputes them, both of which can lead to bias and in which the interpretation of the mean regression effect is complex. Finally, evolutionary models link stabilizing selection to the tails of the distribution of complex traits, which are enriched for rare alleles of large effect.^12,13^ All these examples share a common theme: a variant’s effect on the phenotypic mean does not fully describe the genotype-to-phenotype relationship, yet any move beyond the mean immediately confronts phenotype scale, because a strictly monotonic transformation can turn a pure location shift into a variance or tail effect and vice versa.

There are methods to model several of these more complex, and biologically informative, SNP-phenotype relationships. Variance QTL methods test for genetic effects on phenotypic dispersion, using tests of equal variance across genotypes^14^.

Double generalised linear models,^15,16^ or heteroskedastic linear mixed models (HLMM), estimate mean and log-variance effects jointly.^17^ These models have been used to screen for gene–environment interactions in biobanks.^10,18^ Separately, quantile regression has been used to detect effects that differ across quantiles of the phenotype,^19–21^ while quantile-based summaries have also been used to quantify variability effects.^22^ Further, explicit transformation-optimisation approaches have been developed to search for a transformation under which genetic effects are approximately constant across the distribution,^11^ and finite mixture models separate latent subgroups such as seropositive and seronegative individuals.^23,24^ While insightful, these approaches lack a common footing: each method estimates one pre-specified model, and results from different models are hard to compare, even though they may have similar phenotypic effects, and offer competing explanations of observed SNP effects that are not pure shifts.

Outside these specific cases, modelling a new type of SNP-phenotype relationship in GWAS requires a custom solution. Researchers must choose a model, develop or adapt software to fit it, and then make it fast enough to fit genome-wide (>10 million SNPs) in biobanks (>400,000 samples). In practice the true model is usually unknown, so several candidate models would each need to be fitted genome-wide and compared on a common measure of fit, and a mis-specified model can produce false positives, false negatives or loss of power. Equally important, existing variance-QTL and quantile-regression tests are inherently scale-dependent.

In this paper, we describe a method to estimate SNP effects in a large family of parametric models using the *Method of Quantiles* (MoQ; Koenker, 2005).^25^ The method replaces the mean regression at the heart of GWAS with unconditional quantile regression. Instead of modelling the mean of an outcome Y conditional on a (genotype) X, quantile regression models quantiles (e.g. the 5th percentile, the median) of the distribution of a phenotype, given a genotype.^26,27^ This first stage makes no assumption about the shape of the phenotypic distribution; it assumes only that each allele changes a given quantile by a fixed amount.

After quantile regression, the second stage of MoQ extracts estimated parameters (e.g. mean effects and their standard errors) of any user defined parametric model underlying the quantile function. For intuition, consider a SNP’s quantile profile: its per-allele effect on each percentile of the phenotype. A SNP that only shifts the mean moves all percentiles by the same amount (a flat profile, e.g. every allele carrier’s phenotype increases by the same amount), whatever the shape of the phenotype distribution. A SNP that increases the spread alone would have negative effects in lower percentiles and positive effects in upper quantiles, while a variant that both shifts and spreads the distribution may simply have a smaller, rather than negative, effect in the lower tail, and a SNP that affects skew moves the tails differently from the middle (a curved profile). MoQ can be applied to estimate a wide array of parametric models including: normal, log-normal, skewed and heavy tailed distributions, finite-mixtures of these distributions, variance effects on all these distributions, variance effects in (parts of) their mixtures, and censoring models (e.g. Tobit).^28^ This flexible two-stage method, the Genomic Method of Quantiles (G-MoQ) and accompanying software, is described in detail in Methods.

Throughout, we describe a SNP’s effect by how it changes the phenotype distribution. A **shift** moves every percentile by the same amount; this is the effect assumed by standard GWAS. A **spread** effect widens or narrows the distribution, while a **proportional** effect scales higher percentiles further. Because any single variant’s apparent shift, proportional, or spread profile changes with the phenotype scale chosen before analysis, the same biological effect can look qualitatively different across transformations.

Testing transformations one by one cannot therefore settle whether a putative variance, interaction, or tail effect is genuine biology or an artefact of phenotype scale. Here we show that because any strictly increasing transformation preserves every individual’s rank, it rescales every variant’s quantile profile and covariance by the same positive curve, acting as a single rigid rotation in noise-whitened space (Methods). Principal components of whitened quantile profiles therefore measure the intrinsic dimensionality of genetic effects across all strictly monotonic transformations at once: a one-dimensional genetic architecture can be rotated onto pure shifts by one transformation, whereas a two-dimensional architecture rules out strictly monotonic scale artefacts, and higher dimensions flag hidden subgroup or disease structure.

First, we validate G-MoQ in simulations and apply it to real data where a ground truth is available: from a quantile GWAS of testosterone in the whole sample, run without considering sex, G-MoQ recovers SNP effects on female testosterone, male testosterone and mixture membership (here, sex), which we compare with sex-stratified GWAS. We then model IgG antibody levels against two polyomaviruses as a mixture of a low (unexposed) and a high (exposed) component. For JC polyomavirus, the lead variant in the human leukocyte antigen (HLA) region acts mainly on membership of the high component, most consistent with an effect on exposure or seroconversion, whereas a FUT2 variant mainly shifts antibody levels in both components.

Finally, we apply this scale-invariant framework across 21 quantitative trait analyses in UK Biobank. Five traits, including height and IGF-1, are effectively one-dimensional and close to pure shifts on an appropriate scale. Fifteen traits are irreducibly two-dimensional, ruling out scale artefacts across all strictly monotonic transformations; opening their scale-free second dimension blind to clinical labels or modifiers separates recorded liver disease and gene–BMI interaction in ALT, gene–sex interaction in sex-adjusted urate, gene–smoking interaction in lung function, cholesterol-lowering medication effects in LDL, and within-locus recessiveness in bilirubin. In HbA1c, three scale-invariant dimensions are required; excluding diagnosed diabetes collapses the trait to two dimensions (which still separate glycaemic from red-cell turnover loci), and a blind Stage 2 mixture model recovers established type 1 and type 2 diabetes loci.

## Results

G-MoQ works in two stages. Stage 1 estimates each SNP’s effect on the unconditional quantiles of the phenotype. Stage 2 uses the derivatives of those quantiles with respect to the parameters of a model of interest (for example the mean and variance of the phenotype) to convert the quantile effects into SNP effects on the model’s parameters. Because Stage 1 does not depend on the model, one quantile GWAS can be read through any number of models in Stage 2. In simulations, both stages gave unbiased estimates with calibrated standard errors, with minor departures in small samples or specific scenarios (Supplementary Note 1; **Supplementary Figs. S1–S6**; **Supplementary Tables S1 and S2**).

### G-MoQ can separate unique components of mixtures even when parts of the mixture heavily overlap

To test the real-world performance of G-MoQ we considered GWAS of testosterone. Testosterone has a highly bimodal distribution, driven by sex-specific mean differences (**Figure 1**). Men have much higher levels of testosterone than women, such that the distributions of testosterone between men and women barely overlap. Furthermore, the genetic effects on testosterone are also uncorrelated between men and women (LD score regression (LDSC) rg = 0.015, SE 0.04, between the sex-stratified GWAS used here, consistent with previous estimates^29^), so a variant’s effect in one sex says almost nothing about its effect in the other, and a sex-blind analysis cannot recover both by estimating a single shared effect. In other words, variant effects interact with sex, and it is this interaction, not the difference in distributions alone, that makes a pooled estimate hard to interpret.

**Figure 1.**
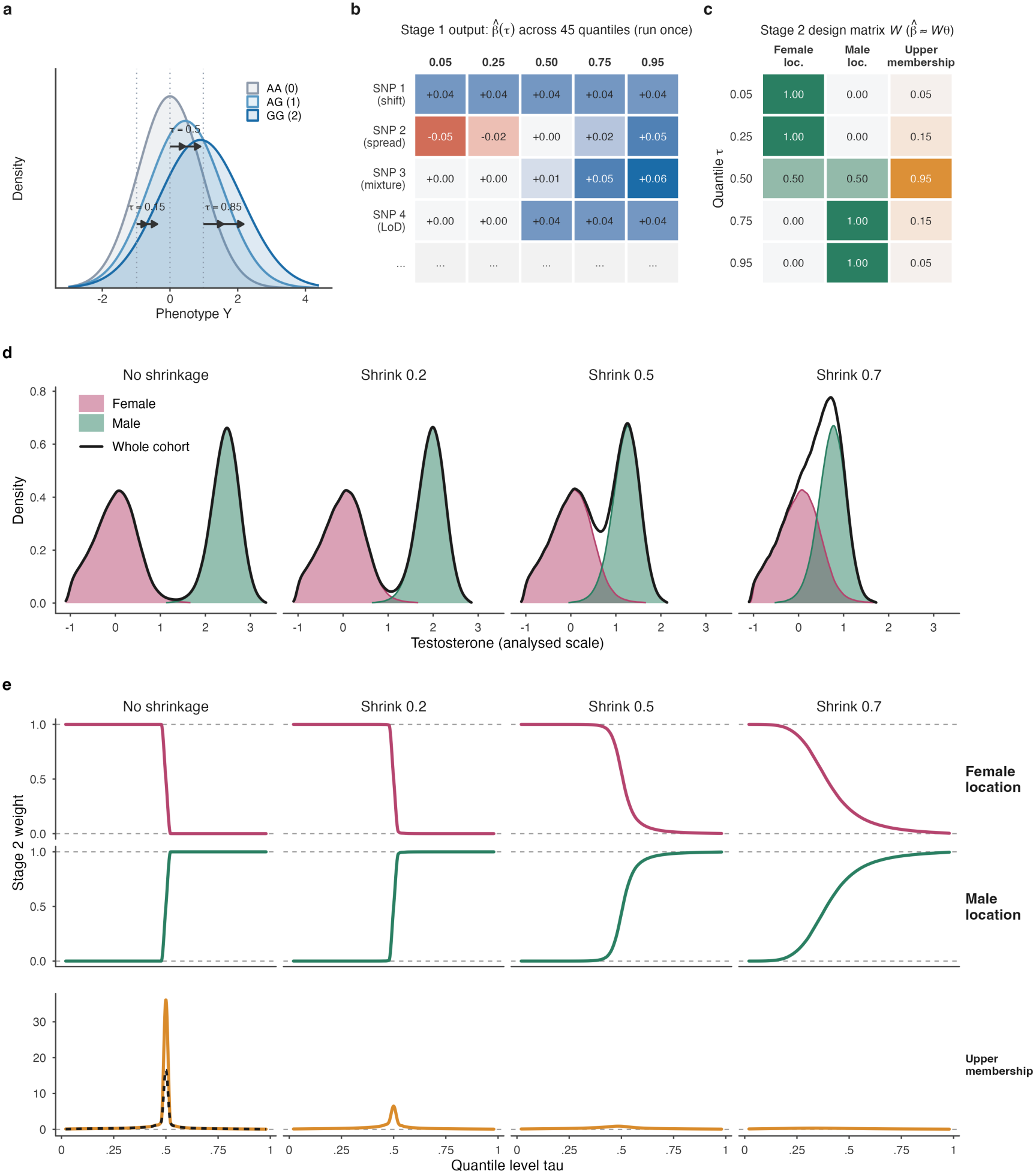
Overview of G-MoQ and its application to a sex-blind two-component testosterone mixture. **a–c,** Conceptual workflow of G-MoQ. **a,** Stage 1 unconditional quantile regression estimates each variant’s additive per-allele shift across 45 quantiles (τ = 0.02 to 0.98) of the phenotype distribution (shown for genotypes AA, AG and GG). **b,** Running Stage 1 once produces a matrix of SNP quantile-effect profiles (M SNPs × 45 quantiles) and a pooled 45 × 45 sampling covariance matrix. **c,** Stage 2 projects each SNP’s quantile profile onto the design matrix W of any user-specified parametric model (columns give the derivative of each quantile with respect to each model parameter), yielding per-allele parameter estimates by ordinary least squares. **d,** Empirical UK Biobank log testosterone distributions (n = 399,710; 199,572 female, 200,138 male) with no shrinkage and in three arms in which male–female separation is shrunk by 0.2, 0.5 and 0.7 to increase overlap. The black curve is the whole-cohort distribution seen by the sex-blind Stage 1 scan; shaded areas show its female and male components scaled by their shares. **e,** Stage 2 design-matrix weights for the fitted two-component skew-normal mixture: female location, male location and membership γ (log-odds of belonging to the upper, male component). Solid lines use model-density weights; the dashed line in the unshrunk arm shows the hybrid membership weight, dividing the membership column by the Stage 1 kernel density (Methods).

This makes testosterone an ideal test: we can run G-MoQ of the phenotype in the whole sample (agnostic to sex) and then estimate three parameters per SNP: its effect on mean testosterone in females, its effect on mean testosterone in males, and γ, its effect on the log-odds of belonging to the upper (male) component of the distribution, that is, in effect a GWAS of sex (a “membership” effect). Although this last parameter is in principle null across autosomal SNPs, GWAS of chromosomal sex have shown non-null effects, likely due to selection or participation bias.^30^ As a sex-stratified reference we ran GWAS of testosterone in females and males separately on the same 399,710 individuals (199,572 female, 200,138 male) using REGENIE,^31^ and a logistic-regression GWAS of chromosomal sex in the same individuals.

First, we ran G-MoQ Stage 1 recentred influence function (RIF) regression across 45 quantiles (excluding sex as a covariate). This gives us the quantile profile. Then in Stage 2, we modelled the combined log-testosterone distribution as a two-component skew-normal mixture with female mean, male mean, and component-membership (γ) effects per SNP (**Figure 1a–e**; Methods), generating a mixture design matrix W. For Stage 2 we then regressed each SNP’s quantile profile from Stage 1 on the mixture design matrix W in ordinary least squares with the pooled Stage 1 covariance (Methods). As testosterone is a well-separated mixture, we used the Stage 1 kernel density for the membership weight avoiding density misfit in the near-empty gap between modes (hybrid weights; Methods and Supplementary Note 2).

G-MoQ estimates closely matched the sex-stratified REGENIE reference (**Figure 2**). In the unshrunk phenotype, genome-wide correlations across all 1.2 million variants were 0.963 (females) and 0.927 (males), rising to ≥ 0.99 at genome-wide significant variants (p < 5 × 10⁻⁸), with regression slopes of 1.03 and 1.02 (**Figure 2a**; **Table S3**). LD score regression genetic correlations were 0.999 for both sexes and 1.00 between γ and chromosomal sex (**Figure 2b**).

**Figure 2.**
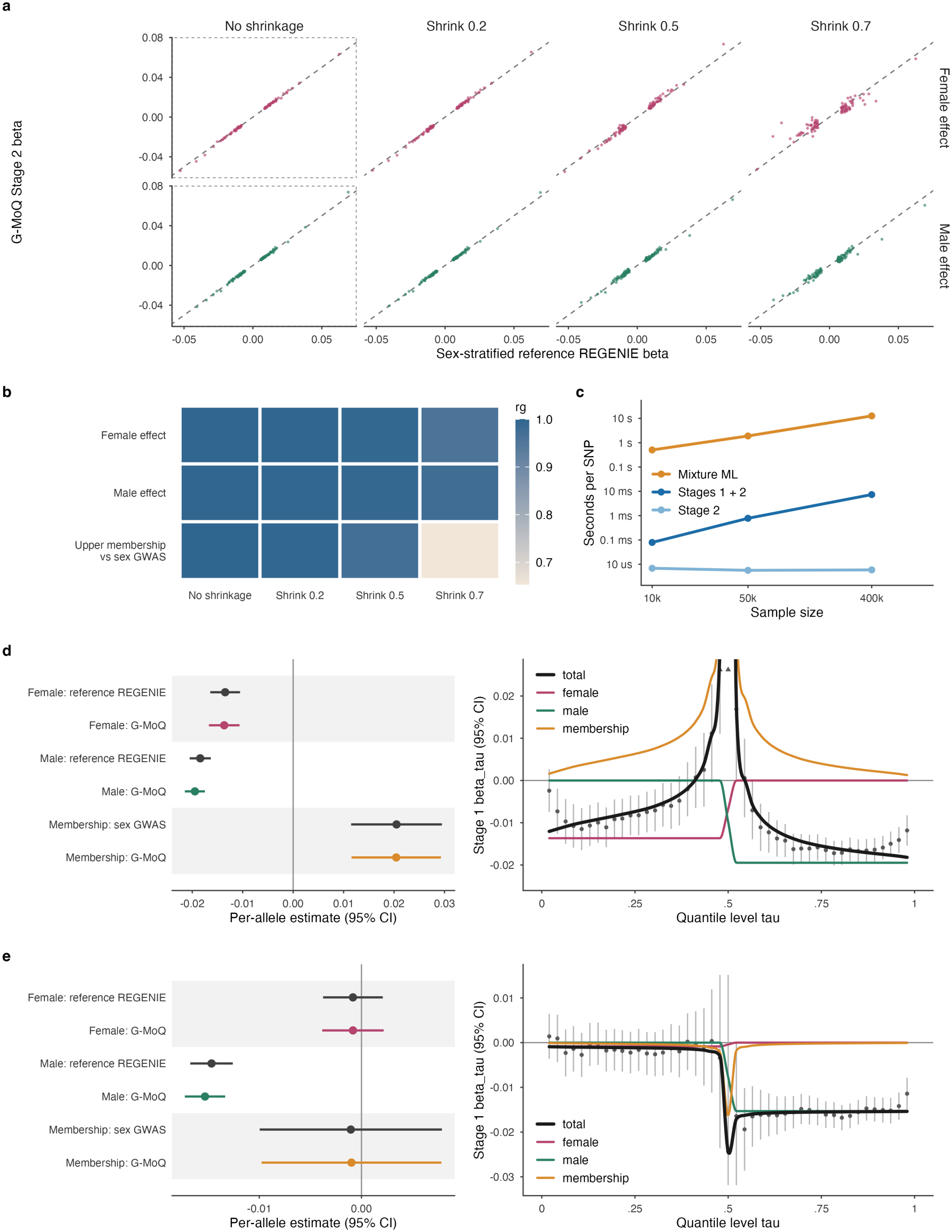
Recovery of sex-specific testosterone effects from a sex-blind analysis. n = 399,710; the sex-stratified reference is REGENIE in the same 199,572 female and 200,138 male participants. Stage 2 is the mixture model of Fig. 1, fitted by ordinary least squares with the pooled Stage 1 covariance. **a,** G-MoQ female and male estimates against the sex-stratified reference at reference lead variants (two-sided P < 5 x 10-8), by degree of shrinkage; r is the Pearson correlation and the slope is from ordinary least squares, both over the plotted leads; the dashed line is y = x; all panels use hybrid weights (Methods). **b,** LD score regression genetic correlation of each G-MoQ component with its reference: sex-stratified GWAS for the female and male components, and a GWAS of chromosomal sex in the same participants for membership. **c,** Computational cost per additional variant on one core against sample size, for direct mixture maximum likelihood, G-MoQ Stages 1 and 2, and Stage 2 alone given the Stage 1 output. **d,e**, Two exemplar loci selected by a rule fixed in advance: rs1260326, with effects on all three parameters, and rs7097461, with a male-specific effect. Left, per-allele estimates with 95% confidence intervals; right, Stage 1 quantile effects (grey, 95% confidence intervals) with the fitted profile (black) and each parameter’s contribution. Few participants lie between the modes, so effects near tau = 0.5 are very imprecise and values beyond the axis are drawn at its edge as triangles. Membership is oriented to the upper (male) component.

To test recovery under heavy overlap of mixtures, we shifted male testosterone downward by F = 0.2, 0.5, and 0.7 of the inter-sex mean difference, leaving female values unchanged (**Figure 1d**). Even at F = 0.7, where the combined distribution appears unimodal, correlations at genome-wide significant variants stayed ≥ 0.94 and genetic correlations stayed ≥ 0.96 in both sexes (**Figure 2**a,b), while membership recovery declined as the mixtures overlapped (rg = 1.00, 0.97, and 0.65; **Table S3**).

Importantly, Stage 1 is run once, after which different models can be fitted to the same quantile GWAS summary statistics. In simulations with 400,000 participants, G-MoQ Stages 1 and 2 together took 7.3 ms per additional variant on one core, compared with 12.7 s for direct mixture maximum likelihood with six starting values - a roughly 1,700-fold speedup while refitting Stage 2 alone took 5.85 µs per variant (a separate in-memory batch of 1.2 million projections took 6.18 s; **Figure 2c** and **Supplementary Fig. S5**), allowing multiple separate models to be fitted at almost no additional compute cost.

For example, the sex-stratified REGENIE reference estimates themselves are attenuated because standard UK Biobank testosterone analyses drop the 37,037 women (15.7%) below the 0.35 nmol/L assay limit of detection (attenuating female effects by roughly 42% relative to a fitted left-censored Tobit model). While dedicated per-variant Tobit models could address this in principle (but are much too computationally expensive to run at every variant), G-MoQ can fit both the left-censored Tobit model and the sex-blind mixture from the Stage 1 estimates by retaining below-limit observations at the assay floor and restricting Stage 2 ordinary least squares to uncensored quantiles, agreeing closely with fitted female Tobit estimates (slope 0.992, r = 0.9996 across the 97 female lead variants) and recovering 147 of 151 female censored G-MoQ loci in a genome-wide sex-blind scan (Methods; **Extended Data Fig. 1**).

### G-MoQ decomposes antibody associations into membership and level effects

We next applied G-MoQ to a clinically relevant mixture: antibody levels to specific pathogens. Unlike testosterone, where sex provides an external label for each component, here the components overlap and neither is observed. In reality, the assay result may reflect background antibody noise in those unexposed, while for those exposed, it likely measures the actual antibody level. For this, we focused on two polyomaviruses, JC polyomavirus (JCV) and Merkel cell polyomavirus (MCV). These are common human infections, with moderate seroprevalence (between 20 and 80% depending on age and population).^32^ Importantly, for both viruses, the measured antibody distribution between those seronegative (not exposed) and those seropositive (exposed) overlap substantially (**Figure 3a**), meaning that a meaningful proportion of the population is of uncertain serostatus. Traditionally, hard cutoffs are used to define serostatus, but these are less accurate than finite mixture models,^23,24^ although a mixture model still assigns intermediate probabilities to individuals in the region of overlap.

**Figure 3.**
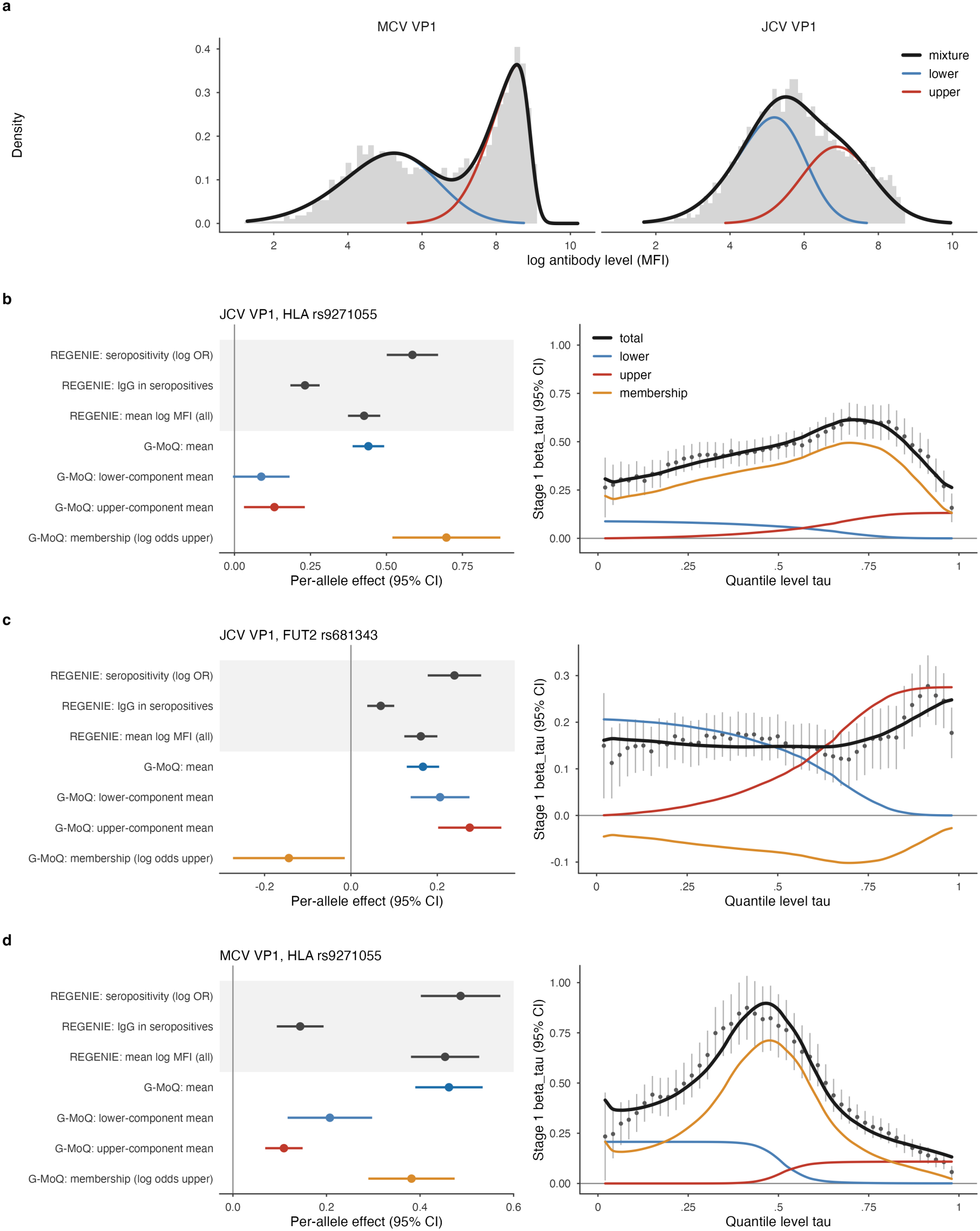
Decomposition of antibody associations into membership and level effects. UK Biobank JC and Merkel cell polyomavirus VP1 IgG, log mean fluorescence intensity; n = 9,145. **a,** Phenotype histograms with the fitted two-component skew-normal mixture that defines the Stage 2 weights: total density (mixture) and the lower and upper components. MCV VP1 is bimodal, so its components can be read as seronegative-like and seropositive-like groups; JCV VP1 is unimodal and its components describe shape rather than exposure groups. **b-d,** Three lead variants: JCV VP1 at HLA (rs9271055), JCV VP1 at FUT2 (rs681343) and MCV VP1 at HLA (rs9271055). Left, per-allele effects with 95% confidence intervals from REGENIE on all-sample log MFI, on assay-defined seropositivity (log odds) and on IgG among seropositive participants, beside the G-MoQ mean and the three mixture parameters: lower-component mean, upper-component mean and the log odds of membership of the upper component. Right, Stage 1 quantile effects (grey, 95% confidence intervals) with the fitted profile (black) and each parameter’s contribution. At JCV, HLA acts mainly through membership, and at MCV it also moves both component means; FUT2 shifts both component means with little effect on membership. Stage 2 is ordinary least squares with the pooled Stage 1 covariance (Methods). MFI, mean fluorescence intensity.

We analysed IgG antibody levels against the viral protein 1 (VP1) antigen for JCV and MCV in 9,145 UK Biobank participants (of 9,623 with measurements). Although both assays target a VP1 antigen, these are virus-specific antigens and should be interpreted as distinct antibody traits. To align our analyses with previous antibody GWAS^33^, we first analysed each virus using conventional strategies: an additive GWAS of log IgG in all participants, a binary GWAS of assay-defined seropositivity using the hard threshold supplied by the assay provider, and a quantitative GWAS of IgG level among individuals classified as seropositive.^33^ The all-sample GWAS estimates the total effect of a variant on mean antibody level, which combines effects on exposure and on antibody level. The seropositive-only analysis has limitations: conditioning the quantitative GWAS on seropositivity can introduce index-event or collider bias when a variant also influences the probability of seropositivity35,36 and because the assay threshold is an imperfect proxy for true infection history, a variant that shifts antibody level can appear as a seropositivity association and *vice versa*.

We then applied G-MoQ to the same measurements. For each virus, we estimated SNP effects across 45 quantiles of the antibody distribution and then fitted a two-component skew-normal mixture to the log antibody distribution, giving a lower and an upper component. We then fitted Stage 2 G-MoQ models to estimate SNP effects on three interpretable mixture parameters: the lower-component mean, the upper-component mean, and the log-odds of membership in the upper component. The two component means are effects conditional on membership of that component. If membership and antibody level share causes (for example, general immune responsiveness or exposure dose), a variant that changes membership also changes who is in each component, which can shift the component means without any direct effect on antibody level, a form of collider bias, although variants can identify joint effects on parameters without bias when there is no such common cause. We then tested each parameter individually and all three jointly. The joint test asks whether a SNP has any effect on the antibody, while the parameter-specific tests indicate which part of the distribution carries the association.

Genome-wide, G-MoQ recovered every locus found by normal GWAS (4 JCV and 5 MCV loci in 500-kb windows) with genomic inflation close to 1 (λ 0.99–1.02; **Extended Data Fig. 2**; **Supplementary Table S4**). The HLA and *FUT2* loci illustrate this. In HLA, both JCV and MCV showed strong signals across conventional and G-MoQ analyses. For example, at rs9271055, all analyses in REGENIE (seropositivity, IgG total, IgG in seropositive) across both antigens had large effects, so these GWAS analyses cannot tell whether the locus acts on exposure, on antibody level, or both. In contrast, G-MoQ analyses at the same loci show quite a different signal at JCV and at MCV. With JCV, G-MoQ suggested that this allele acted primarily on fitted mixture membership, while at MCV the allele affected all three components (**Figure 3**b,d).

The *FUT2*-region signal on chromosome 19 provides a further example. *FUT2* defines blood group secretor status and has previously been linked to multiple infection susceptibility and antibody phenotypes including polyomaviruses.^36–38^ FUT2 has been associated with JCV seropositivity,^33^ with BK polyomavirus antibody levels,^39^ and with JCV and BK polyomavirus IgG levels, which were higher in non-secretors^40^. In JCV, the *FUT2*-region lead was rs681343 at chr19:49,206,462, 212 bp from the *FUT2* non-secretor nonsense variant rs601338 and in near-complete linkage disequilibrium with it (1000 Genomes European r² = 0.996). G-MoQ attributes the JCV association mainly to a shift in level: the C (secretor) allele lowered both component means (z = −5.9 for the lower and −7.4 for the upper component) with a smaller effect on membership (|z| = 2.2). It therefore shifted antibody levels across the whole distribution.

In summary, conventional analyses at both these loci estimate a weighted average of effects on exposure and on immune response, because the cut-off between seropositive and seronegative clearly splits those with prior infection across both mixtures, and standard GWAS models (even conditioning on seropositive populations) cannot unpick this. These immune mixtures illustrate the direct biological payoff of distributional GWAS: without an arbitrary assay cutoff, G-MoQ separates susceptibility or seroconversion (*HLA*) from quantitative antibody level (*FUT2*, whose whole-distribution shift registers as seropositivity only because the JCV cutoff sits at the mode; Supplementary Note 3).

### Scale-invariant dimensionality separates scale-reducible, heterogeneous and mixture traits

For most quantitative traits, the underlying genetic model is unknown. A variant may shift every percentile by a fixed amount (a **shift**), scale the trait by a constant factor (a **proportional** effect, equivalent to a shift on the log scale), widen the distribution (a spread or variance-QTL effect, often used to screen for gene–environment or gene–gene interactions), or combine these mechanisms. In practice, these models are nearly indistinguishable at a single locus and depend heavily on phenotype scale and transformation (**Figure 4**a,b): on a right-skewed trait such as BMI, a raw-scale location–scale model spans the same two-dimensional space as an additive-plus-proportional model, and the pure shift, proportional and combined profiles sit within 11° of one another.

**Figure 4.**
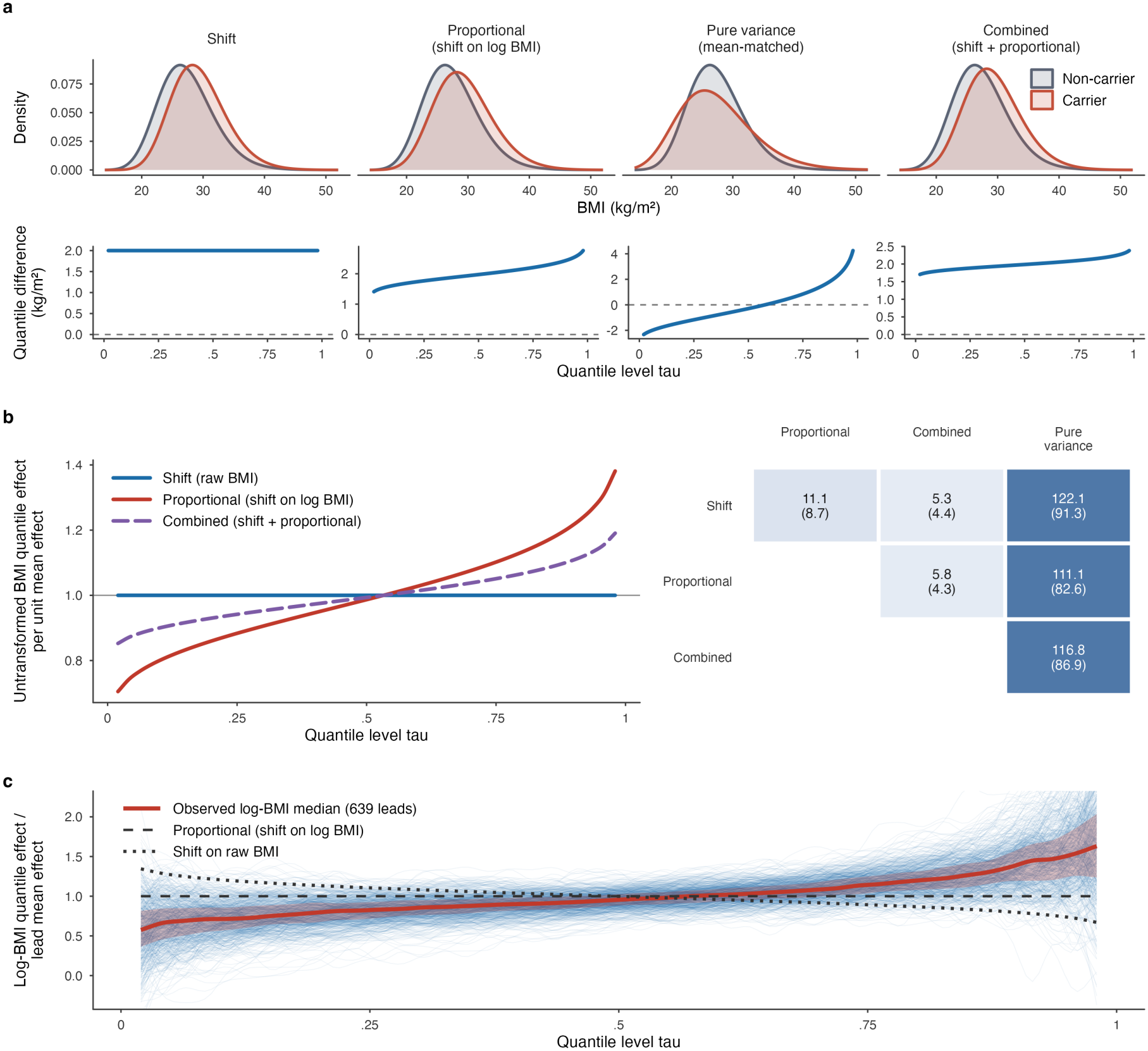
Competing genetic models produce nearly collinear quantile profiles, and log transformation does not flatten BMI. *n* = 461,320. **a,** Analytic illustration on a log-normal baseline fitted to Stage 1 untransformed BMI quantiles: non-carrier and carrier distributions (top) and quantile differences (bottom) for an allele raising mean BMI by 2 kg/m² (exaggerated for display) under a raw-scale shift, a proportional effect (shift on log BMI), a mean-matched variance effect on log BMI and a combined shift and proportional effect. **b,** The three mean-changing models as quantile-effect profiles per unit mean effect on untransformed BMI (left) and pairwise angles among all four models in the noise-whitened metric, with quantile-space angles in brackets (right). **c,** Empirical Stage 1 quantile profiles of the 639 BMI lead variants analysed on **log BMI**, each divided by its mean effect (blue), with pointwise median and interquartile range (red). On the log-BMI scale, a proportional effect on raw BMI is a flat shift (dashed line at 1) and a raw-BMI additive shift slopes downward (dotted curve); observed profiles reject a raw shift in favour of a proportional effect at 570 of 639 leads (89%; 90% on untransformed BMI, reverse at one lead on each scale) and remain steeper than a log-scale shift (Methods).

Body mass index (BMI) illustrates why trying transformations one by one cannot resolve this ambiguity. Even after log-transformation, the 639 UK Biobank BMI lead variants still tilt steeply upward together, from 0.58 times their mean effect at the 2nd percentile to 1.63 times at the 98th (**Figure 4c**; 89% reject a raw-scale shift). This could represent a number of genetic models: shift effect on a BMI scale that is supra-log, a proportional effect on BMI on the log scale, variance effects, or an interaction. For any given SNP, one can define a monotonic transformation to make it purely a “shift” effect, but this transformation may not apply to other SNPs.

This exposes the central objection to any single-scale variance scan on a given SNP: an untested nonlinear transformation could always turn every variant back into a pure shift. Testing familiar scales one by one (untransformed, log, Box–Cox) can never settle this, because infinitely many monotonic transformations exist.

G-MoQ resolves the scale problem directly by analysing the *K* × 45 matrix of Stage 1 quantile profiles across *K* approximately independent lead variants together (Methods). After whitening each profile by the Stage 1 covariance so sampling noise is isotropic and normalising to unit length, any strictly increasing transformation of the phenotype preserves every individual’s rank and rescales all *K* profiles and their covariance by the same positive curve (the derivative of the transformation at each quantile). In noise-whitened space, this shared rescaling acts as a single rigid rotation applied to all *K* loci simultaneously (Methods). A rigid rotation leaves every pairwise angle between loci, every eigenvalue and the number of principal components supported above a parallel-analysis null strictly invariant across all monotonic transformations (untransformed, log, Box–Cox, rank-inverse normal or any order-preserving warping). If one component is supported and does not cross zero, a single monotonic transformation can flatten every locus onto a pure shift; if two or more components are supported, no monotonic transformation can flatten them all at once, because a rigid rotation cannot collapse a plane into a line.

Once whitened principal components establish how many scale-free dimensions are present, distributional moments provide a direct way to interpret those shapes on a given scale. For example, the 1^st^ moment captures where it sits (i.e. the mean, or shift), the second moment how widely it is spread, the third moment how asymmetric it is (skew), and so on. A variant that changes the distribution can be summarised the same way, by how much it changes each of these moments. Here, we used L-moments, which are defined directly from the quantile function. L-moments describe a distribution by comparing randomly drawn individuals: the first L-moment is simply the mean, the second L-moment is proportional to the expected difference between the higher and lower of two random draws (spread), and the third to the expected difference between the upper and lower gaps among three sorted random draws (asymmetry), and so on. Equivalently, each L-moment is a fixed weighted sum of the quantiles, with weights that are constant for location, rise linearly across the distribution for spread, and are U-shaped for asymmetry (**Extended Data Fig. 3a**). Because they are weighted averages of quantiles, a variant’s effect on each L-moment is the same weighted average of its Stage 1 quantile effects, obtained without fitting any model and with a standard error that follows from the Stage 1 covariance. We used them to summarise effects on location, spread and asymmetry, and to test whether shifting and stretching the empirical distribution described each profile adequately.

We applied this scale-invariant framework across 21 quantitative trait analyses in UK Biobank, comprising quantile profiles for 10,598 lead variants (**Figures 5 and 6**; **Table S5**). Verifying the transformation algebra numerically, whitened principal-component spectra were invariant across untransformed, log, and Box–Cox transformations applied via the quantile derivative (maximum difference < 10⁻¹⁰; **Figure 5c**), and independent Stage 1 scans of untransformed and log BMI reproduced the same dimensionality closely (Methods). Five analyses supported a single principal component: albumin, height, mean corpuscular haemoglobin, total protein, and IGF-1 (**Figure 6b**). For the first four, L-moments showed little systematic spread, consistent with predominantly pure shifts on the analysed scale. IGF-1 illustrates how transformation resolves a one-dimensional trait: its 644 lead variants tilt downward on the log scale and upward when untransformed, yet rotate together onto a flat pure shift under a Box–Cox transformation (λ = 0.57, close to the square root; **Figure 5a**). Fifteen analyses supported two principal components, ruling out scale artefacts across all monotonic transformations and establishing genuine locus-specific heterogeneity. For example, in gamma-glutamyl transferase (GGT) no monotonic transformation can flatten all genetic effects (**Figure 5b**): log transformation flattens the high-precision lead rs2650000 while leaving rs12373325 steeply tilted upward, and the trait-flattening Box–Cox transformation (λ = −0.67) flattens the median across all 454 leads only by bending rs2650000 downward and rs12373325 upward.

**Figure 5.**
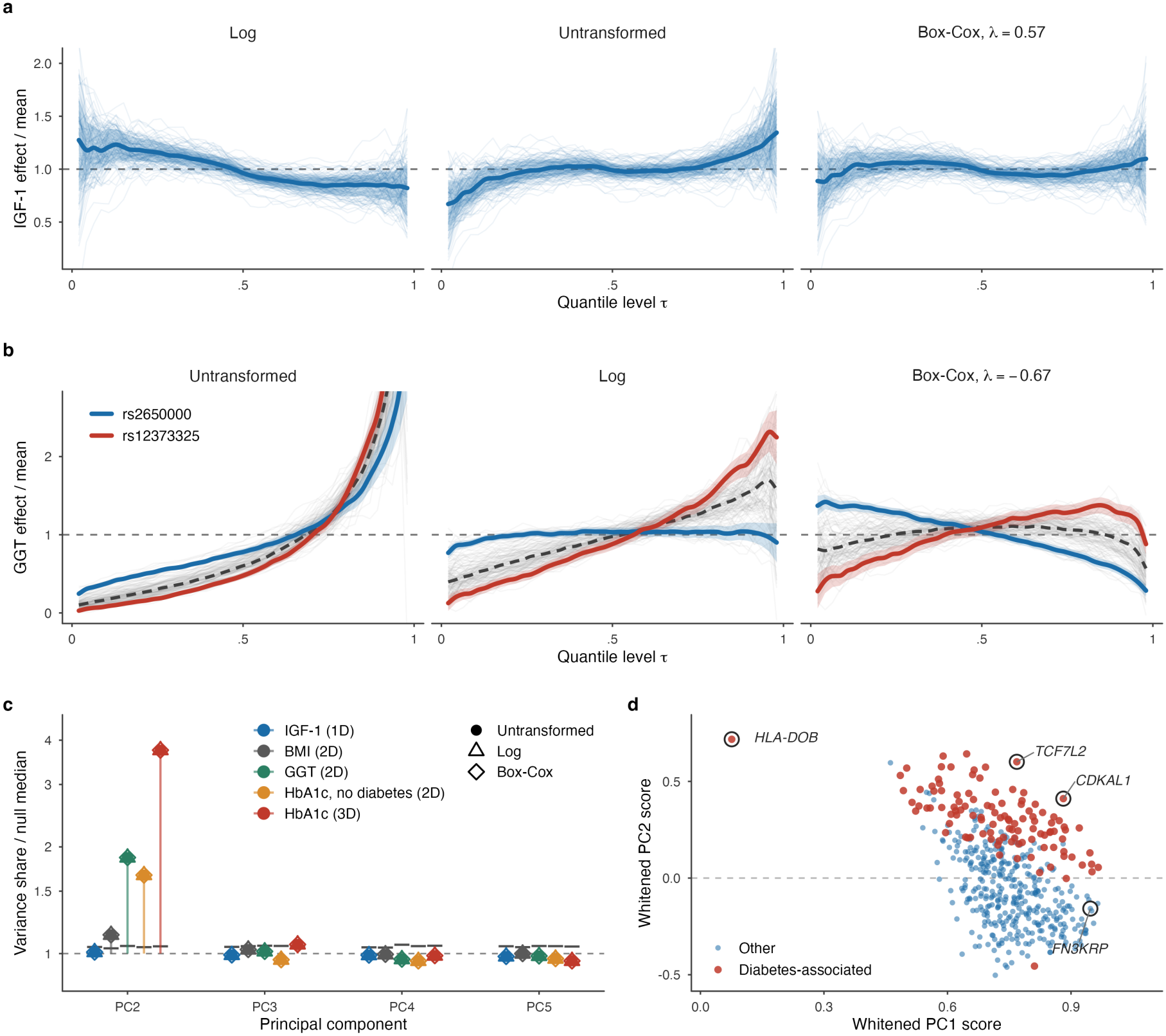
Scale-invariant dimensionality separates scale-reducible, heterogeneous and mixture traits. UK Biobank lead variants; quantile profiles are converted across transformations directly from Stage 1 output (Methods). **a,** One-dimensional trait: IGF-1 (644 lead variants; n = 438,938) on log, untransformed, and Box–Cox (λ = 0.57) scales, each profile divided by its mean effect. Thin lines show the 120 most precise leads; heavy line and band show the pointwise median and interquartile range across all 644 leads; dashed line, pure shift. All leads rotate together onto a flat shift under one transformation. **b,** Two-dimensional trait: GGT (454 lead variants; n = 441,089) on untransformed, log, and Box–Cox (λ = −0.67) scales. Grey lines show the 120 most precise leads and the dashed grey line the pointwise median across all leads; coloured curves and bands show two high-precision leads (rs2650000 and rs12373325, 95% confidence intervals). Log transformation flattens rs2650000 while leaving rs12373325 steeply tilted; the trait-flattening Box–Cox transformation bends the two variants in opposite directions, showing that no monotonic transformation flattens both. **c,** Ratio of observed whitened principal-component variance share to its parallel-analysis null median for PC2 to PC5 (ticks, null 95th percentile; dashed line, 1) across untransformed, log, and Box–Cox transformations for five traits. Symbols for all three transformations coincide identically (maximum difference < 10⁻¹⁰), demonstrating exact scale invariance and separating one-dimensional (IGF-1), two-dimensional (BMI, GGT, HbA1c without diabetes), and three-dimensional (HbA1c) genetic architectures. **d, PC1 and PC2 scores of unit-length whitened profiles for the 472 log HbA1c leads** (n = 441,144), coloured by association with diabetes (logistic regression in the same participants, two-sided Bonferroni P < 0.05/472; Pearson r = 0.81 between PC2 and diabetes z statistic). Exemplar diabetes loci (TCF7L2, HLA-DOB, CDKAL1) separate cleanly from a comparison locus matched on absolute mean-effect z (FN3KRP) purely from quantile-profile geometry. GGT, gamma-glutamyltransferase; IGF-1, insulin-like growth factor 1; PC, principal component.

**Figure 6.**
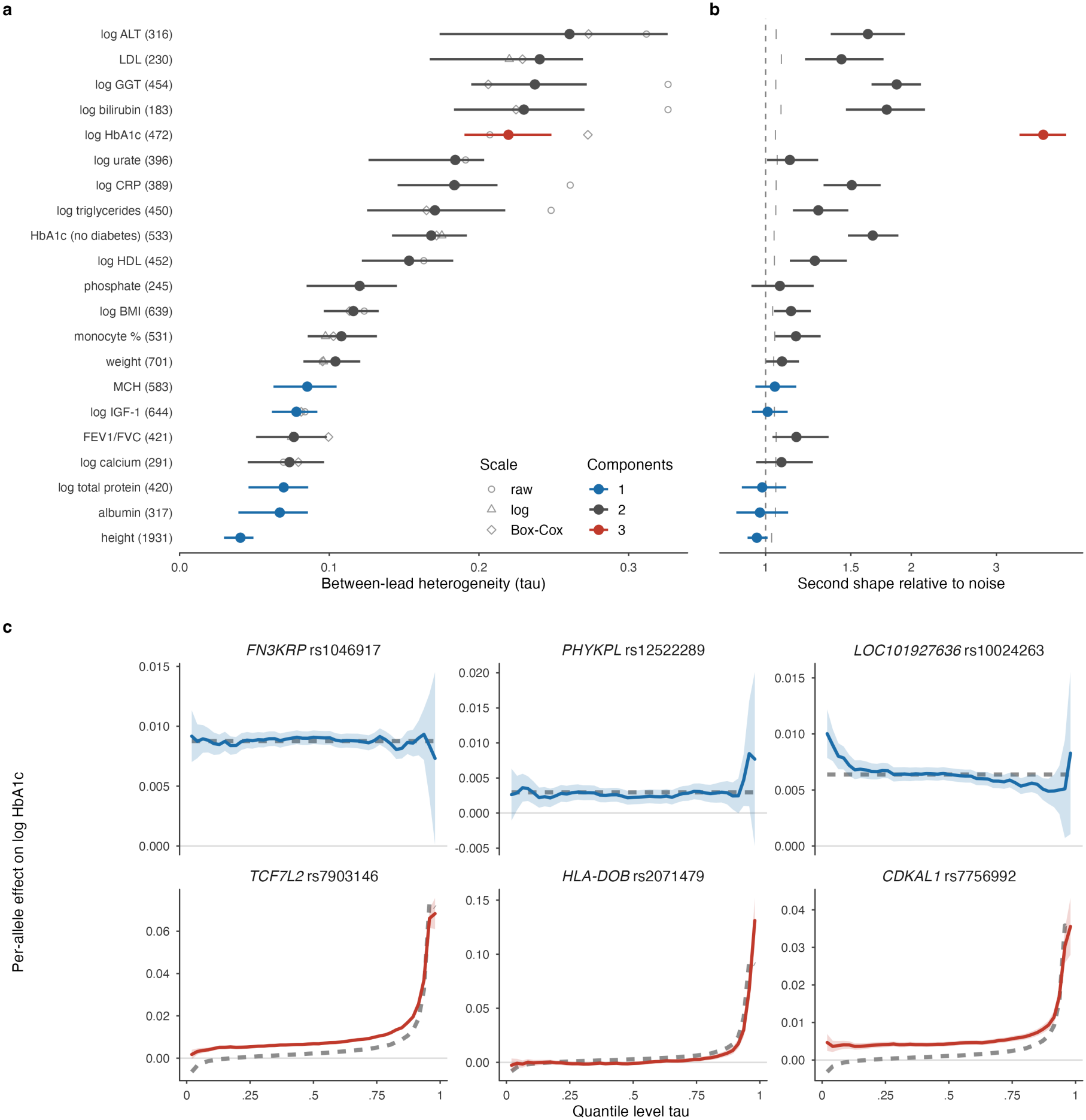
Heterogeneity of genetic effects between lead variants across quantitative traits. 21 UK Biobank trait analyses (20 traits); 10,598 lead variants in total, with leads per trait in brackets. **a,** Between-lead heterogeneity: the between-lead standard deviation of orthonormalised tilt per unit level (on the unit-standard-error basis), around the trait’s common ratio. Values are shown for the analysed phenotype with 95% bootstrap confidence intervals; grey symbols, the same estimate for the untransformed, log-transformed and Box-Cox-transformed phenotype. Colour, principal components above noise. Heterogeneity was tested by a one-sided Cochran Q test; every trait has P ≤ 1.4 × 10⁻⁴, not adjusted for multiple comparisons. **b,** Share of shape variance explained by the second principal component relative to its expectation if every lead shared one shape (parallel-analysis null median; tick, null 95th percentile), with 95% bootstrap intervals over leads (Methods); 1 indicates that the lead variants’ effects act on the trait with one shape, under any transformation. **c,** Per-allele effects of six lead variants on log HbA1c, with 95% confidence intervals. Top row: each variant has similar effect on the phenotype across all of its quantiles. Bottom row: each variant has a stronger effect on log HbA1c in the upper quantiles. Variants in each column were matched on the magnitude of their mean-effect z statistic. The bottom row variants were chosen as they had the largest asymmetry beyond shift and spread (diabetes, logistic regression in the same participants, two-sided P < 0.05/472). Dashed grey lines (in the six boxes) are least-squares fits of a single mechanism: a pure shift (top) and a change only in membership of the diabetes-enriched mixture component (bottom) (Methods).

### Scale-free heterogeneity uncovers distinct biological mechanisms across two-dimensional traits

Knowing that 16 of 21 trait analyses require at least two dimensions rules out phenotype-scale artefacts across all strictly monotonic transformations, but it does not by itself tell us what biology creates the second dimension. To test what drives those locus-level differences, we used each lead variant’s scale-invariant PC2 score from the noise-whitened PCA: a single number per variant measuring how strongly its quantile-effect curve departs from the trait’s typical genetic shape (near zero for a typical variant, large for an outlier), computed from the quantitative trait alone without clinical diagnoses, environmental exposures or medication records. For each trait, we tested whether variants with large PC2 scores were the same variants that interact with a known modifier (by running standard genotype × modifier regressions across the same lead variants and correlating the interaction z-statistics with PC2 scores), associate with an underlying disease, or show non-additive inheritance (**Figure 7**; **Table 1**).

**Figure 7.**
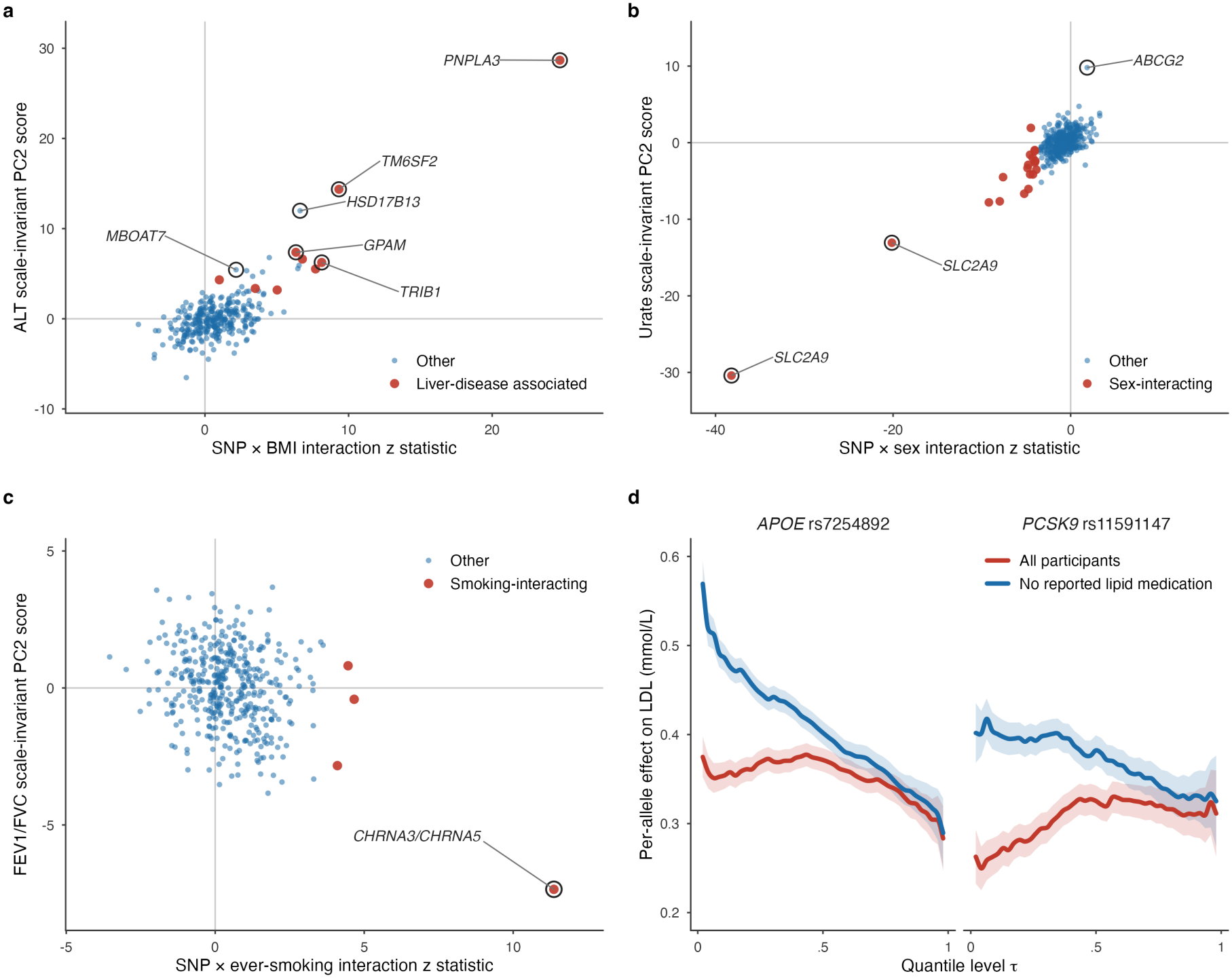
Scale-invariant PC2 scores uncover distinct biological mechanisms across two-dimensional traits. UK Biobank lead variants; PC2 scores in a–c are projections of unnormalised whitened Stage 1 quantile-effect profiles blind to clinical diagnoses, environmental modifiers and medication use (Methods). a, ALT (316 lead variants; n = 439,662): PC2 score against SNP × BMI interaction z (Pearson r = 0.745, nominal two-sided P = 3.8 × 10⁻⁵⁷), coloured by association with recorded liver disease (13,882 cases among 441,106 participants; logistic regression, two-sided Bonferroni P < 0.05/316). Canonical fatty-liver loci (PNPLA3, TM6SF2, HSD17B13, GPAM, MBOAT7, TRIB1) populate the upper-right tail. b, Log urate (396 lead variants; n = 440,735; sex-adjusted in Stage 1): scale-invariant PC2 score against SNP × sex interaction z (Pearson r = 0.82, two-sided P = 2.9 × 10⁻⁹⁸), coloured by Bonferroni SNP × sex significance (two-sided P < 0.05/396); female-biased SLC2A9 variants separate cleanly from ABCG2. c, FEV1/FVC (421 lead variants; n = 344,396): scale-invariant PC2 score against SNP × ever-smoking interaction z (Pearson r = −0.27, two-sided P = 2.0 × 10⁻⁸), coloured by Bonferroni SNP × ever-smoking significance (two-sided P < 0.05/421); the smoking-dependent CHRNA3/CHRNA5 locus (rs12914385; PC2 = −7.4, interaction z = 11.4) stands apart from all other variants. d, Per-allele quantile-effect profiles (95% confidence intervals) on LDL at APOE (rs7254892) and PCSK9 (rs11591147) in all participants (n = 440,443) and after excluding 76,089 participants reporting cholesterol-lowering medication (n = 364,354). Statin treatment pulls high-LDL carriers into the lower tail, creating an inverted-U curve that flattens once statin users are excluded. ALT, alanine aminotransferase; BMI, body mass index; FEV1/FVC, forced expiratory volume in 1 s to forced vital capacity ratio; LDL, low-density lipoprotein cholesterol.

**Table 1.** Biological mechanisms uncovered by scale-invariant dimensionality across UK Biobank quantitative traits. Summary of two-dimensional and three-dimensional traits dissected blind to diagnoses, environmental modifiers, or medication use (Methods). PC2 ratio is the whitened second-component variance share divided by its parallel-analysis null median; correlations are Pearson r across the indicated LD-clumped lead variants (nominal two-sided P values in the same cohort). HbA1c PC2 scores used unit-length whitened profiles; all other reported PC2 correlations used unnormalised whitened profiles.

| **Trait (leads)** | **Dim. (PC2 ratio)** | **Biological association** | **Key loci** | **Quantitative evidence** |
|---|---|---|---|---|
| Log HbA1c (472) | 3D (3.75×) | Diabetes-enriched mixture | *TCF7L2, HLA-DOB, CDKAL1* | PC2 vs diabetes r = 0.81; after diabetes exclusion, 3D → 2D and log-scale skewed leads 69/472 vs 4/533 |
| Raw HbA1c, no diabetes (533) | 2D (1.67×) | Glycaemic vs red-cell turnover pathways | *TCF7L2, GCK vs HK1, HFE, ANK1* | PC2 vs diabetes r = 0.64 (het z r = 0.66) across 266 shared leads |
| Log ALT (316) | 2D (1.63×) | Recorded liver disease and SNP × BMI interaction | *PNPLA3, TM6SF2, HSD17B13, GPAM, MBOAT7* | PC2 vs SNP × BMI r = 0.74 (P = 3.8 × 10<sup>−57</sup>); vs recorded liver disease r = 0.70 (P = 1.5 × 10<sup>−47</sup>) |
| Log urate (396) | 2D (1.12×) | Gene × sex interaction (despite sex adjustment) | *SLC2A9 vs ABCG2* | PC2 vs SNP × sex r = 0.82 (P = 2.9 × 10<sup>−98</sup>) |
| FEV1/FVC (421) | 2D (1.16×) | SNP × ever-smoking interaction | *CHRNA3/CHRNA5 (rs12914385)* | PC2 vs SNP × ever-smoking r = −0.27 (P = 2.0 × 10<sup>−8</sup>); largest \|PC2\| at rs12914385 (−7.35) |
| Log CRP (389) | 2D (1.51×) | SNP × BMI interaction | *LEPR, IL1RN, CRP* | PC2 vs SNP × BMI r = 0.57 (P = 1.3 × 10<sup>−34</sup>) |
| LDL (230) | 2D (1.43×) | Profile differences by reported lipid medication | *APOE, PCSK9, LDLR vs APOB, ABCG8* | Leads with significant asymmetry beyond shift and spread fell from 6/230 to 0/230 after excluding reported cholesterol-lowering medication |
| Log bilirubin (183) | 2D (1.78×) | Non-additive genotype-dosage effects | *UGT1A1 vs SLCO1B1* | PC2 vs quadratic-dosage z r = 0.59 (P = 3.0 × 10<sup>−18</sup>) |

In four traits, variant PC2 scores mapped directly onto environmental interactions or undiagnosed disease. In ALT (316 lead variants), variants with large PC2 scores were the exact variants whose effect on ALT increased with BMI (correlation between each variant’s PC2 score and its genotype × BMI interaction z-statistic, r = 0.74, P = 3.8 × 10⁻⁵⁷; **Figure 7a**) and with association z-statistics for recorded liver disease (r = 0.70, P = 1.5 × 10⁻⁴⁷); the largest positive PC2 scores included established liver-disease loci such as PNPLA3, TM6SF2 and HSD17B13. In urate (396 lead variants), even though sex was included as a covariate in Stage 1, variant PC2 scores closely tracked whether a variant had different effects in women and men (correlation with genotype × sex interaction z-statistics, r = 0.82, P = 2.9 × 10⁻⁹⁸; **Figure 7b**), separating strongly female-biased SLC2A9 variants from ABCG2; in men alone, the PC2 ratio fell near the parallel-analysis null threshold.

In lung function (FEV1/FVC; 421 lead variants), variant PC2 scores tracked genotype × ever-smoking interaction (r = −0.27, P = 2.0 × 10⁻⁸; **Figure 7c**), driven by the smoking-dependence locus CHRNA3/CHRNA5, which stood far apart from every other variant (PC2 = −7.4, interaction z = 11.4); in never-smokers, the PC2 ratio fell near the parallel-analysis null threshold. In CRP (389 lead variants), variant PC2 scores similarly tracked genotype × BMI interaction (r = 0.57, P = 1.3 × 10⁻³⁴) and weakened when participants with acute inflammation (> 10 mg/L) were excluded (**Table 1**).

Variant PC2 scores also exposed unmodelled drug treatment and non-additive (recessive) inheritance, whereas BMI provided an instructive contrast. In LDL cholesterol (230 lead variants), statins are prescribed preferentially to people with high LDL and pull carriers of LDL-raising alleles down into the lower tail of the measured distribution. At major loci such as APOE and PCSK9, this blunts the genetic effect in the lower quantiles and bends their quantile-effect curves into an inverted-U shape (**Figure 7d**). Excluding the 76,089 participants reporting cholesterol-lowering medication straightened those curves and reduced the number of leads with significant asymmetry beyond shift and spread from six to zero across the same 230 leads. In bilirubin (183 lead variants), variant PC2 scores correlated with within-locus dominance—how far each variant’s heterozygote effect departs from the midpoint between homozygotes (r = 0.59, P = 3.0 × 10⁻¹⁸; **Table 1**)—separating the recessive Gilbert’s syndrome locus UGT1A1 from additive hepatic-uptake loci such as SLCO1B1.

BMI (639 lead variants) showed the opposite pattern. When we tested each BMI lead variant for interaction with a leave-one-chromosome-out BMI polygenic score, 81% of variants had a larger effect in people with higher polygenic risk (about 12% larger on log BMI per standard deviation of the score, and 1.61× larger in the top versus bottom decile at FTO; **Extended Data Fig. 4** and **Supplementary Table S6**). Because that amplification applies almost uniformly across all loci, it matches BMI’s shared upward tilt (although this cannot be distinguished from a nonlinear phenotype scale); by contrast, the cross-fitted correlation between polygenic-score interaction residuals and residual tilt across independent sample halves was 0.05 (P = 0.11). Together, these traits show how scale-invariant PC2 scores separate shared, scale-confounded trends from locus-specific biology.

### The additional HbA1c component motivates a disease-related mixture model

Finally, HbA1c provides an example for a trait with three supported effect patterns (location, spread and upper-tail skew across the 45 quantiles, which we then model parametrically with a two-component mixture). HbA1c is interesting: in people without diabetes, levels are quite low, but in people with diabetes, levels are markedly higher. It is plausible that genetic effects might influence HbA1c by (i) increasing the odds of diabetes, or (ii) influencing HbA1c levels in those with or without diabetes. We hypothesized these might have different quantile profiles. With participants with diabetes included, 69 of 472 lead variants showed asymmetry beyond that explained by shift and spread, 58 of which were associated with diabetes (**Extended Data Fig. 5**). After excluding participants with diabetes of any type (doctor-diagnosed or using insulin, defined independently of HbA1c; Methods), only two components were supported (**Figure 6b**), and the corresponding count fell to 4 of 533 leads when both analyses used log-transformed HbA1c. Although the samples and lead sets differ, this reduction suggests that diabetes-related subgroup structure contributes to the additional dimension. Even within this diabetes-free cohort, the remaining two-dimensional axis separated occult glycaemic pathways (*TCF7L2*, *GCK*, *CDKAL1*, *ADCY5*) from erythrocyte-lifespan and iron-turnover loci (HK1, HFE, ANK1; Pearson r = 0.64 between unit-length non-diabetic PC2 scores and diabetes z statistics across 266 shared leads; **Table 1**).

To investigate this interpretation, we fitted a two-component skew-normal mixture to log HbA1c (blinded to diabetes status) and used G-MoQ to estimate genetic effects on each component’s location and on membership of the upper component (**Figure 6c**). The two mixture components describe parts of the phenotype distribution; the three principal components supported for HbA1c describe patterns of genetic effects. Allowing variants to influence either component’s location or their relative membership provides a candidate interpretation of the three-dimensional signal. As for the antibodies, the component-location effects are conditional on membership and are potentially subject to collider bias. The upper component was enriched for diabetes, although its estimated weight of 11.4% exceeded the observed diabetes prevalence of 4.7%, indicating that it captures broader distributional heterogeneity than recorded diabetes status alone.

The genetic associations supported this interpretation. Across the 472 HbA1c leads, both scale-invariant whitened PC2 scores (Pearson r = 0.81; **Figure 5d**) and z statistics for upper-component membership (Spearman correlation 0.81 with hybrid weights and 0.78 with model weights) tracked diabetes association. Meanwhile, z statistics for lower-component location closely tracked those for HbA1c in participants without diabetes (r = 0.98–0.99 with either weighting approach). The mixture therefore separates a pattern related to diabetes susceptibility from variation in HbA1c outside diagnosed diabetes. Consistent with this, the three leads with the largest skew beyond shift and spread (one per 1 Mb) were rs7903146 in TCF7L2, rs2071479 in HLA-DOB and rs7756992 in CDKAL1 (**Figure 6c**), all established diabetes loci (*TCF7L2* and *CDKAL1* for type 2 diabetes, the HLA region for type 1), (selected by largest positive skew beyond shift and spread among diabetes-associated leads, one per 1 Mb). A change only in membership of the upper component described most of each of these three profiles, and a pure shift described the leads matched to them on mean effect but without skew (**Figure 6c**).

Together, these examples close the loop between model-free geometry and parametric modelling. Scale-invariant principal components determine how many dimensions of distributional effect a trait carries under any monotonic transformation: one dimension identifies a scale-reducible trait (such as IGF-1); two dimensions rule out monotonic scale artefacts and distinguish biological mechanisms across traits (recorded liver disease, gene–environment and gene–sex interactions, clinical treatment, and Mendelian recessiveness; **Figure 7**; **Table 1**); and a third dimension uncovers hidden subgroup structure blind to clinical labels (as in HbA1c), directly motivating a Stage 2 mixture model that recovers established disease loci.

## Discussion

We present G-MoQ, a two-stage method that, based on unconditional quantile regression (Stage 1) and the Method of Quantiles (Stage 2), can estimate a wide array of parametric models of the relationship between genetic variants and phenotype, including models motivated by specific biological hypotheses, from a single quantile GWAS. In simulation G-MoQ recovered known parameters, and for testosterone it reproduced a sex-stratified reference without using sex. Its practical gains are that one quantile GWAS serves many models, and that each model is fitted from the quantile curves rather than refitted to individual-level data: for a two-component mixture, refitting from existing Stage 1 output was over two million times faster per variant than direct mixture maximum likelihood at N = 400,000 (5.85 µs versus 12.7 s; about 1,700 times faster including Stage 1) with comparable estimates in simulation.

In antibody measurements, modelled as a mixture of two skew-normal distributions, G-MoQ decomposed known associations into effects on component membership and on antibody level conditional on component membership, although collider bias should temper strong causal interpretations. At *HLA*, the lead variant acted mainly on membership for JCV, and on membership and both component means for MCV, consistent with an effect on exposure, seroconversion or classification above the assay threshold. At *FUT2*, which other studies have reported as a seropositivity locus, the secretor-tagging variant mainly shifted antibody levels in both components; because the JCV assay threshold lies at the mode of the distribution, such a shift registers as a seropositivity association in a thresholded analysis.

For complex traits without a known generative model, shift, proportional, and variance models predict nearly identical quantile profiles, and whether any single variant looks like a shift or a spread depends on phenotype scale. By showing that strictly monotonic transformations act as rigid rotations on noise-whitened quantile profiles, G-MoQ resolves the scale problem across all transformations simultaneously. Across 21 quantitative trait analyses, five traits are effectively one-dimensional and reducible to pure shifts on an appropriate scale, 15 are irreducibly two-dimensional and one (HbA1c) is three-dimensional, ruling out strictly monotonic scale artefacts. Dissecting those scale-free second dimensions across six traits shows that they reflect diverse biological mechanisms rather than a single phenomenon, separating latent disease, gene–environment and gene–sex interactions, statin treatment and recessive effects across ALT, urate, lung function, LDL, CRP and bilirubin. In HbA1c, a third scale-invariant dimension motivates a blind mixture model that recovers established type 1 and type 2 diabetes loci, while non-diabetic HbA1c separates glycaemic from red-cell turnover pathways.

In G-MoQ we have developed a general way of stating biologically motivated models as predicted quantile profiles, so that they can be tested against the data and against each other. Because many mechanisms predict the same quantile profile, a profile alone rarely identifies a mechanism; G-MoQ makes such indistinguishability explicit, which is itself informative, and interpreting the results still requires care. The method systematically leverages quantiles across the phenotypic distribution, deriving its power to distinguish between models by comparing models’ predictions about observations away from the center of the distribution. G-MoQ can encompass prior application of quantile GWAS.^21,41,42^ It can also encompass theoretical biological or evolutionary models that make predictions about the tails of the distribution,^9,10,12,13^ and potentially non-linear multivariate analysis^43^, within one framework in which models can be compared. We offer efficient software to facilitate bringing all these forms of distributional genetic analysis into a single framework. G-MoQ complements rather than replaces standard GWAS: its location summary reproduced additive GWAS estimates closely (r ≥ 0.998 at genome-wide significant variants; **Extended Data Fig. 6**), but when a variant acts only on the mean, standard linear GWAS is the more powerful test.

Phenotype scale has long been a central ambiguity in distributional genetics: for any single variant or parametric model, the chosen transformation determines whether an effect looks like a pure shift or also alters spread. Recent quantile-regression methods such as SIQReg^12^ address this by seeking a single transformation that makes non-genetic covariate effects (age, sex and ancestry principal components) as constant across quantiles as possible. G-MoQ takes a different, complementary approach. Rather than trying to infer one “correct” transformation to remove quantile dependence, we treat distributional shape as biological signal and use noise-whitened principal components to measure how many distinct effect patterns exist across loci simultaneously, invariant to every monotonic transformation (**Figure 5**).

This distinction reflects a deeper biological point: apparent scale effects are often driven by biological interactions, clinical treatments and latent subgroups rather than by measurement scale alone. Because different predictors and different genetic loci engage different interacting pathways, the transformation that flattens one predictor rarely flattens another. Consistent with this, SIQReg itself found that optimal transformations differed across non-genetic covariates in 22 of 25 traits, and on BMI its polygenic-score transformation (−1.32, matching our genetic estimates of −1.32 across strong leads and −1.51 for the polygenic score) differed markedly from its pooled covariate estimate (−0.21), where sex and age reverse sign across the distribution and cannot be flattened by any strictly increasing transformation. That disagreement does not demonstrate that a trait lacks a meaningful biological scale; rather, it shows that interacting mechanisms naturally generate predictor-specific and locus-specific quantile shapes that no single transformation can reconcile (**Figure 6a**). By separating scale-reducible shared tilts from irreducible multi-dimensional heterogeneity without choosing a transformation first, G-MoQ avoids both discarding interaction-driven biology and mistaking scale artefacts for mechanism.

A further practical extension is assay limit-of-detection censoring, which is common across clinical chemistry, hormone, and proteomics platforms. Because fixed-threshold censoring leaves every quantile strictly above the lower limit (and below any upper limit) unchanged, retaining censored participants at the boundary in Stage 1 and fitting Stage 2 ordinary least squares across the uncensored quantiles provides a fast genome-wide Tobit analogue without iterative per-variant maximum likelihood. In UK Biobank female testosterone (15.7% below 0.35 nmol/L), this recovers 151 genome-wide significant loci (versus 83 for an 18th-percentile threshold scan) and matches fitted Tobit effect sizes without the attenuation bias of dropping or clamping below-limit observations, and the same formulation extends directly to other censored biomarkers and mixed-state assays (**Extended Data Fig. 1**). One application, that we do not take further here, is the application to non-linear Mendelian randomization. Previous attempts at non-linear Mendelian randomization have failed due to stratification issues (see e.g.^44–48^). However, a recent pre-print suggests that a similar approach to ours might alleviate these issues, and this could be explored further.^49^

There are various limitations to G-MoQ. Firstly, G-MoQ requires that all model parameters on which one wants to infer a SNP effect have a unique mapping to the quantiles of the phenotype distribution, this restricts the models that can be fitted, near-collinear mappings significantly reduce power (**Figure 4b**). While G-MoQ can be used to compare different models (through AIC-like and BIC-like scores), it cannot be used to infer whether a model is true; this is a property of statistical model assessment in general,^50^ not of G-MoQ. G-MoQ can only be used to test whether a biologically-motivated model is empirically adequate, whether it is more adequate than a competing model. However, seemingly very different models may have very similar predictions across quantiles and may therefore be hard to distinguish even with large sample sizes; in such cases a non-parametric, moment or PCA based descriptive approach is the more reasonable strategy.

Interpreting quantile effects as effects on individuals at a given position in the distribution also assumes that genotype preserves individuals’ rank order, the rank-invariance assumption also discussed in the non-linear Mendelian randomization literature.^45,46^ This assumption is not required for interpretation of the principal components, but is important if one is to make causal interpretations at the individual level.

Overall, G-MoQ provides a unified, scale-free platform for distributional genetics. From one fast quantile GWAS, it deconvolves known latent states such as immune serostatus and antibody level, addresses phenotype-scale ambiguity across all strictly monotonic transformations simultaneously, and uses scale-invariant quantile geometry to separate latent disease states, interactions, treatment effects and dominance across human quantitative traits.

## Methods

### Development of fast and unbiased unconditional quantile regression (UQR)

Many approaches to unconditional quantile regression (UQR) are available, but most are either computationally slow, or are forms of conditional QR. Conditional quantile regression does not fit our purpose as it models the outcome distribution conditional on the covariates, whereas we target SNP effects on the unconditional (population) phenotype distribution. Despite its name, UQR allows adjustment for covariates (e.g., confounders): covariates enter the RIF regression (below) as additional regressors, and the coefficient on genotype is the unconditional partial effect, the effect of a small change in the genotype distribution on a quantile of the original phenotype distribution with the covariate distribution held fixed.^20^ Equivalently (Frisch–Waugh), the RIF and the genotype are both residualised on the covariates before the genotype slope is estimated.^51^ For a nuanced applied overview of differences between conditional and unconditional quantile regression see ref. 22.

We implemented, in a Python package (Stage 1 of G-MoQ), a tool that performs Recentered Influence Function (RIF) regression at multiple quantile levels.^20^ By construction of the RIF, its population mean at quantile level τ equals the population τ-quantile itself. Hence, regressing the RIF on genotypes is equivalent to estimating how a change in the genotype distribution moves a given quantile, with the added benefit of using standard OLS tools and closed form estimates. For a trait Y with observation y, this is defined as:

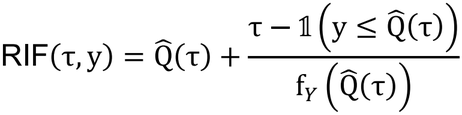

where Q̂(τ) is the empirical quantile at level τ, 1(·) is the indicator function, and f_Y_(·) is the probability density of Y estimated once on the sample by Gaussian kernel density estimation with Silverman’s rule-of-thumb bandwidth (1.06 σ̂ N^−1/5^). This is a nonparametric density estimate: the Gaussian kernel only sets the shape of the smoothing window, and no normality of Y is assumed. At a single quantile, the density rescales the effect estimate and its standard error equally and therefore cancels from that z statistic.Q̂(τ)Q̂(τ)Q̂(τ)Q̂(τ)

This transformation allows the quantile-specific unconditional SNP effects to be estimated via computationally efficient OLS regression on the RIF values, avoiding the iterative optimisation required by traditional quantile regression. Standard errors, and the full T × T covariance matrix of a SNP’s quantile effects (45 × 45 here), come from a pooled estimator. Let Ψ be the n × T matrix of covariate-residualised RIF values; then we obtain the covariance matrix Σ_0_ = Ψ′Ψ/n (which we estimate once per trait and chromosome), and the covariance of SNP s’s quantile effects is Σ_*s*_ = Σ_0_/*d_s_*, where d_s_ is the sum of squares of the covariate-residualised genotype.

Specifically, the diagonal terms of that matrix are the variances of each estimated SNP effect. This assumes that the genotype does not change the covariance of the RIF residuals, which holds for small per-allele effects. Across 500 chromosome 22 BMI variants, pooled standard errors matched exact per-individual HC0 sandwich standard errors (median ratio 1.000, 5th–95th percentile 0.995–1.005). The package also provides a block score jackknife^52^ (individuals randomly assigned to 1,000 blocks; leave-one-block-out estimates from accumulated per-block sufficient statistics), which we used only in the simulations. Stage 1 is implemented in Python with a C++/OpenMP kernel (timing benchmarks in **Supplementary Fig. S2** and Supplementary Note 1).

### The Method of Quantiles: from quantile effects to model parameters

Suppose a phenotype (Y) is related to a genotype (G), the effect-allele dosage coded 0,1,2, through a data-generating model: among individuals with genotype *g*, *Y* has a parametric distribution with cumulative distribution function (CDF) *F*(*y*; *θ*(*g*)) and density *f*(*y*; *θ*(*g*)), where *θ*(*g*) collects the distribution’s parameters at genotype *g* (note that *θ*(*g*) could be a vector). The SNP acts by changing *θ* with *g*, and our goal is to estimate that change. Specifically:

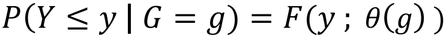

Here F is a fixed parametric family, so genotype affects the distribution of Y only through *θ*(*g*).

Now, by definition, the quantile function is the inverse of the CDF:

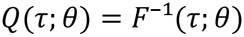

Hence, we also have that

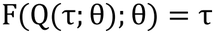

Differentiating this identity on both sides with respect to a parameter *θ*_j_ of *θ*(*g*) using the chain rule gives the quantile derivative used for the weights below, which needs only the model’s CDF and density:

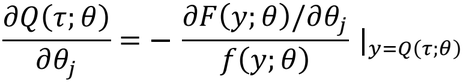

Stage 1 estimates each SNP’s effect on T phenotype quantiles (T = 45 equally spaced levels between τ = 0.02 and 0.98 in this paper). For SNP G, it estimates:

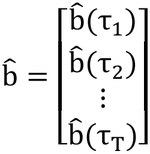

where:τ_1_, τ_2_, … , τ_T_ are the quantile levels at which the Stage 1 quantile GWAS is run, T is the number of quantile levels, b̂(τ_t_) is the estimated effect of the SNP on quantile τ_t_. So b̂ describes the shape of the SNP effect across the phenotype distribution. For each model parameter θ_j_, we compute a weight function, the derivative of the quantile function with respect to that parameter at the baseline *θ*₀:

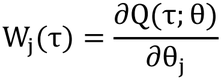

Collectively, these partial derivatives form the T × J design matrix W (entries Wtj = ∂Q(τt; θ0)/∂θj), giving a first-order Taylor linearisation of the quantile function around the baseline θ0 (accurate to second order in per-allele effect size; **Supplementary Fig. S3**; worked derivation in Supplementary Methods).

To first order, the model-implied SNP effect on quantile τ is then approximately:

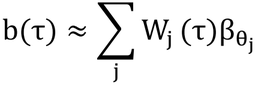

Across all quantiles, substituting the estimated quantile effects (b̂), we obtain a linear model with a known design matrix W, whose error is the Stage 1 estimation error (plus any model misfit):

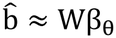

G-MoQ estimates β_θ_ by finding the values for β_θ_ that, for a particular user specified model, best reconstruct the estimated quantile effects. We use the unweighted ordinary least squares estimator throughout:

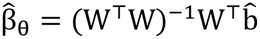

Conditional on the fitted weights, its covariance follows by propagating the Stage 1 covariance through this linear map (a sandwich): with *A* = (*W*′*W*)⁻¹*W*′, the covariance of the estimates is *A*Σ*_s_A*′, where Σ*_s_* = Σ₀/*d_s_* is the pooled Stage 1 covariance of the SNP’s quantile effects (Stage 1, below).

### Statistical assumptions

G-MoQ rests on the following assumptions. (i) Stage 1: the RIF gives a first-order approximation of each quantile effect; covariates enter linearly in the RIF regression; and the pooled covariance assumes that the genotype does not change the covariance of the RIF residuals, which holds for small effects (checked against a sandwich and a jackknife; Figures S1, S6). (ii) Stage 2: the model’s quantile function is differentiable in its parameters; each parameter depends linearly on genotype dosage; and the map from parameter effects to quantile effects is linearised around the baseline, which is accurate to second order in the effect size. The fitted baseline must describe the phenotype distribution well, and W must have full column rank (near-collinear columns reduce precision, as in BMI). (iv) The estimands are population-level effects on quantiles of the phenotype distribution and do not require rank preservation. Reading a quantile effect as the effect in individuals at that quantile would require rank preservation (genotype does not reorder individuals), the same assumption that underlies stratification in non-linear Mendelian randomisation,^45,46^ and we do not make that interpretation.

### Simulations

Full ADEMP simulation designs and numerical results are given in Supplementary Note 1, **Supplementary Figs. S1–S6** and **Supplementary Tables S1–S2**. Briefly, we verified numerical identity and runtime of Stage 1 against ordinary RIF–OLS (S1–S2), Stage 2 recovery against population projection targets (S3), mixture Stage 2 accuracy and speed against direct six-start maximum likelihood (S4–S5), and pooled versus 1,000-block jackknife calibration across sample sizes, minor allele frequencies and empirical mixture separations (S4c, S6; lowest pooled 95% coverage 91.0% for a null location effect at N = 400,000 and MAF = 0.05).

### Empirical analysis

#### Genetic data

All analyses were performed in UK Biobank participants with imputed genetic data held at the MRC Integrative Epidemiology Unit, University of Bristol (quality control described elsewhere^53^). In brief, the upstream sample QC excluded non-European participants and UKB-recommended genetic QC exclusions, including sex mismatch, putative sex-chromosome aneuploidy, and heterozygosity/missingness outliers; the BGEN build also excluded the small set of highly related individuals flagged as related to unusually many participants in the UKB kinship inference. Variant QC was also applied upstream using graded MAF/imputation-info thresholds before generating the dosage BGENs.

We used the UK Biobank^54^ imputed BGEN data release and the corresponding sample file, with REGENIE^31^ leave-one-chromosome-out (LOCO) predictors used where specified below. All analyses were restricted to HapMap3^55^ variants, using the per-chromosome HapMap3 SNP lists (1,217,311 SNPs), which gave 1,200,240 variants after intersection with the BGEN data and exclusion of ambiguous duplicated rsIDs. For JCV and MCV, because of the much smaller sample, we additionally required a minor allele frequency above 0.05 in the analysed cohort, leaving 1,071,464 variants.

#### Phenotypic data

We used phenotype data from UK Biobank, restricting analyses to participants with available imputed genetic data and complete phenotype and covariate data. Of 486,254 participants with BMI and complete covariates, 461,320 were analysed after intersection with the LOCO predictions and the BGEN sample; the same sample was used for log(BMI), height-adjusted weight and the PRS analyses. Of 421,405 participants with a positive testosterone measurement, 399,710 were analysed (199,572 female, 200,138 male). The antibody analyses used IgG MFI measurements against JCV VP1 and MCV VP1; of 9,623 phenotyped participants, 9,145 were analysed. Sample sizes for all traits are given in **Supplementary Table S7**. Details of the UK Biobank antibody assays and phenotype processing have been described previously.^56^

#### Ethics

All analyses performed for this article are re-analyses of data collected by UK Biobank. This research was conducted using the UK Biobank Resource under application number 81499. Participants gave written informed consent. The North West – Haydock Research Ethics Committee renewed UK Biobank’s Research Tissue Bank approval in 2021 (REC reference 21/NW/0157).

#### GWAS via REGENIE

Comparator additive GWAS were run in REGENIE v4.1.2. Where a whole-genome regression step (step 1) was used, it was fitted on directly genotyped autosomal variants passing MAF ≥ 0.01, MAC ≥ 100 (≥ 20 in the serology sample), genotype missingness < 10%, HWE P > 10⁻¹⁵ and sample missingness < 10%, with blocks of 1,000 variants and five-fold cross-validation, and step 2 tested HapMap3 variants in the imputed data with the step 1 leave-one-chromosome-out predictions. This applied to the antibody GWAS and to the sex-stratified testosterone GWAS used as the reference for genetic correlation. The BMI GWAS used to select lead variants, the sex-stratified testosterone GWAS used for per-variant concordance and the GWAS of sex were run in step 2 only, without step 1 predictions (ordinary linear or logistic regression on the same covariates). For each phenotype the comparator used the same sample, covariates and variants as Stage 1. SNP heritabilities and genetic correlations were estimated with LDSC (v2.0.0) on HapMap3 variants, using 1000 Genomes European LD scores. Software versions are listed in **Supplementary Table S8.**

### Empirical application of G-MoQ

#### Stage 1

We performed quantile GWAS at 45 equally spaced quantile levels spanning τ = 0.020 to τ = 0.980, corresponding approximately to the 2nd to 98th percentiles of the phenotype distribution. This was applied to BMI (raw and log), height-adjusted weight, log-transformed testosterone (no shrinkage and three shrunk phenotypes), log-transformed JCV and MCV MFI and 19 further traits (trait survey, below). At each quantile, SNP effects were estimated using recentered influence function regression, giving covariate-adjusted estimates of the effect of genotype on the unconditional phenotype quantile.

For BMI and antibody analyses, models adjusted for age, sex, and the first ten genetic principal components. For testosterone, sex was deliberately omitted from the G-MoQ analysis so that the sex-stratified structure of the testosterone distribution could be recovered from the phenotype distribution itself rather than imposed through covariate adjustment; these models adjusted for age and the first ten genetic principal components. The RIF values and SNP dosages were both residualised on the same covariates (and, where used, the LOCO prediction), so the genotype slope is the covariate-adjusted unconditional quantile effect.

For the main traits (BMI, weight, testosterone and the antibodies), REGENIE leave-one-chromosome-out predictions were included as a covariate. When testing variants on chromosome c, the chromosome-c LOCO prediction L_c_ (built from the other chromosomes) was added as one more column to the covariate residualisation, so that by Frisch–Waugh the genotype coefficient is that in the regression of the RIF on genotype, covariates and L_c_. The phenotype, and therefore its quantiles and the RIF, are untouched, so the estimand remains the unconditional quantile effect; this mirrors the role of LOCO in REGENIE step 2. We did not subtract the LOCO prediction from the phenotype, as previous quantile approaches have done,^21^ because that changes the phenotype distribution and hence the estimand. One Σ0 is estimated per chromosome because the residualisation basis varies by chromosome (LOCO sensitivity checks in Supplementary Methods). Most trait-survey traits were run without LOCO, and the PRS interaction analyses used no LOCO, because the LOCO prediction is itself a polygenic score. Standard errors and the 45 × 45 covariance used the pooled estimator Σ0/ds, propagated into all Stage 2 estimates, joint tests and functionals; the 1,000-block jackknife was used only in simulations (**Supplementary Fig. S6**).

#### Stage 2

For testosterone (all shrinkage arms) and JCV/MCV antibodies, we fitted a two-component skew-normal mixture to the log-transformed phenotype (mixsmsn::smsn.mix, components ordered by location) and computed Stage 2 weights for lower-component location, upper-component location and upper-component membership log-odds γ by central finite differences of the mixture CDF (Supplementary Methods).

In Stage 2 mixture models, the implementation parameterises lower-component membership; we reversed the sign of the membership coefficient and weight column so that γ denotes the log-odds of membership in the upper component. Because the fitted parametric density can misrepresent the near-empty gap between well-separated components, we used a hybrid weight design for all mixtures: location columns retain the fitted mixture density (so they remain coherent component shares summing to 1), whereas the membership column is divided by the Stage 1 kernel density so that f̂ cancels between Stage 1 and Stage 2. Model-density sensitivity analyses, skew-t comparisons, and valley-depth diagnostics (warning threshold 0.8; observed 0.04–1.00 across testosterone arms, 0.74 for MCV and 1.00 for JCV) are detailed in Supplementary Methods and Supplementary Note 2 (**Extended Data Fig. 7**; **Supplementary Tables S3–S4**).

For the female testosterone censoring benchmark, 199,546 women had a numerical measurement and 37,037 were below the 0.35 nmol/L assay limit (UK Biobank reportability code 4). Across 97 female lead variants, signed per-allele estimates from censored G-MoQ were compared against fitted left-censored Tobit regressions (noting that the Tobit optimiser recorded a clean exit at 7 of 97 leads). In the separate genome-wide comparison, pooled-sex loci were matched within 1 Mb to a censored female G-MoQ reference scan; full grid and censoring specifications are given in Supplementary Methods.

For BMI, we fitted seven candidate models on a shifted log-normal baseline (additive shift, multiplicative, proportional, joint additive + multiplicative, log-scale location + variance, full three-parameter shifted log-normal, and model-free level/tilt/bend; **Extended Data Fig. 8**; **Supplementary Table S6**; equations in Supplementary Methods).

#### Model comparison and choice

For model comparison, let *b̂_s_* denote the vector of Stage 1 quantile effects for SNP s and *W_m_* the weight matrix for model m. We estimated *β_θ_*_,*s*,*m*_ by ordinary least squares, as above:

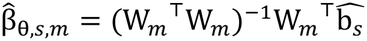

The model’s residual profile is:

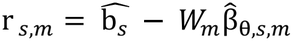

Each model was scored by the full-covariance residual statistic, using the same pooled Stage 1 covariance Σ*_s_* = Σ₀/*d_s_* for every model:

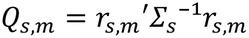

from which we formed an AIC-like and a BIC-like score:

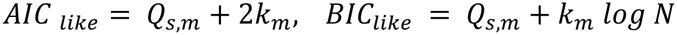

where k_m_ is the number of fitted Stage 2 parameters in model m (the rank of W_m_) and N the number of participants. The penalty 2k is the exact optimism correction under the Σ⁻¹ loss. Because Σ is estimated and the models are fitted by OLS rather than GLS, the scores are plug-in and descriptive; we report differences between models and near-ties (**Extended Data Fig. 8**) rather than assigning a best model to each variant. Equal-rank models were compared by ΔQ calibrated against 20,000 mean-matched Gaussian draws per chromosome (Supplementary Methods).

#### Joint (omnibus) test

For multi-parameter Stage 2 models, we also performed a joint (omnibus) test of whether a SNP affected any fitted model parameter. Let β̂_θ,*s*_ be the vector of Stage 2 parameter estimates for SNP s, and let Σ*_βθ_*_,*s*_ = *A*Σ*_s_A*′ be its covariance matrix, obtained by propagating the Stage 1 covariance through the Stage 2 projection.

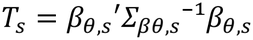

Because Σ*_βθ_*_,*s*_ is estimated, we referred *T_s_* to an approximate Hotelling T² reference distribution: *T_s_*(*ν* − *k* + 1)/(*kν*) ∼ *F*(*k*, *ν* − *k* + 1), where k is the number of tested parameters (the rank of Σ*_βθ_*_,*s*_) and ν the number of participants used to estimate Σ0. Before each test we checked the rank of W, the conditioning (reciprocal condition number ≥ 10⁻¹²) of Σ*_βθ_*_,*s*_ and that ν > k. For the mixture models this was a test with k = 3 across lower-component location, upper-component location and mixture membership.

#### Moment decomposition and principal components

For model-free summaries, each lead’s profile b(u) on τ = 0.02–0.98 was projected onto trapezoid-weighted linear functionals w′b for location, variance, and L-moment spread (2u − 1) and skew (6u² − 6u + 1), with exact pooled variance w′Σ0w/d. Lack of fit of the shift + spread frame was tested by Davies’ method on Q = d r′Σ0⁻¹r, and asymmetry beyond shift and spread by the third L-moment of that residual (Bonferroni within trait).

For principal components, each profile was whitened, y = √d Σ0−1/2 b, using the common across-chromosome covariance in the retained eigenspace (eigenvalues above 10⁻¹⁰ times the largest), then scaled to unit length and decomposed without centring; loadings map back to quantile units as Σ01/2 v. Components were retained by sequential parallel analysis: the observed k-th eigenvalue was compared with 300 simulations of the rank-(k − 1) reconstruction of the unnormalised whitened profiles plus unit isotropic noise, then scaled to unit length (conditional on the selected lead set). For HbA1c (**Figure 5d**; **Table 1**), the PC2 score was the projection of the unit-length whitened profile, (y′v₂)/ǁyǁ; for ALT, urate, FEV1/FVC, CRP and bilirubin (**Figure 7**; **Table 1**), we used the unnormalised whitened projection, y′v₂, which preserves precision weighting while remaining invariant to strictly monotonic transformations.

Between-locus heterogeneity around the trait’s common tilt-to-level ratio was estimated on an orthonormalised shift/spread/bend basis (unit-SE scaling) with a Cochran Q test and 2,000 lead-level bootstrap resamples; trait-level PC2 variance shares were expressed relative to the parallel-analysis null median with 2,000 bootstrap resamples (**Fig. 6a,b**). HbA1c exemplar selection, matching on log absolute mean-effect z, and blind two-component skew-normal mixture fitting (**Fig. 6c**) are detailed in Supplementary Methods.

#### Transforming the phenotype

For any strictly increasing transformation T of the phenotype, quantiles map exactly and the RIF maps affinely at each quantile, so Stage 1 output for one transformation converts to another without rerunning the GWAS: β_T_(u) = T′(Q(u))β(u) and Σ_T_ = DΣ0D, with D = diag(T′(Q(u))) and d unchanged. The only inexact step is the kernel density estimate. Converting Stage 1 output for untransformed BMI to log BMI reproduced a separate log-BMI Stage 1 run (median per-lead r = 0.99999; median absolute error 0.4%). All raw, log, Box-Cox and normal-score analyses were obtained by converting existing profiles. In the whitened metric a transformation is an orthogonal rotation shared by all leads, so the number of principal components and the angles between data-defined directions cannot depend on the transformation. Box–Cox normalising powers and per-lead flattening powers (zero L-moment spread) were computed directly from converted profiles (**Supplementary Table S5**; search details in Supplementary Methods). For comparison with SIQReg,^11^ we computed the BMI flat power with non-genetic predictors in place of genetic ones (sex, age, age² and genetic principal components 1–40, each alone and adjusted for the others) and with the leave-one-chromosome-out BMI PRS, in the Stage 1 BMI sample. Details of the conquer/SIQReg grid comparison are given in Supplementary Methods.

#### BMI lead variants and BMI × PRS interaction

BMI lead variants for model comparison and interaction analyses were taken from the conventional additive BMI REGENIE GWAS. We clumped variants with plink2 using the 1000 Genomes European reference panel (index P < 5 × 10⁻⁸, secondary P < 10⁻³, r² < 0.01, 10 Mb window), giving 639 lead variants, aligned to the BMI-increasing allele and used for every transformation of BMI. The same rule was applied to the REGENIE GWAS of height-adjusted weight, testosterone and the antibodies, and, for survey traits without a REGENIE GWAS, to the Stage 1 location effect. For each lead, the Stage 1 profile was fitted to the shift, multiplicative, joint and vQTL models, and the AIC-like and BIC-like scores were compared descriptively (above).

To test whether BMI-increasing alleles have larger effects in individuals with higher background BMI genetic liability, we used leave-one-chromosome-out BMI PRS interaction models. The PRS was built by clumping and thresholding in PLINK: the REGENIE additive BMI GWAS was clumped against the 1000 Genomes European reference (r² < 0.1 within 250 kb), and index variants with P < 10⁻⁵ were weighted by their GWAS effects. The GWAS was run in the same UK Biobank participants, so the score is in-sample (it explained 9.3% of the variance of log BMI). For a lead on chromosome c, the PRS was the sum of the partial scores of the other 21 chromosomes, standardised over the 461,320 participants, which avoids LD between the tested variant and the PRS. Because the REGENIE LOCO prediction is itself a polygenic score, no LOCO adjustment was used in these models or in the Stage 1 profiles they are compared with. We fitted

Dosages and interactions δ were oriented to the BMI-increasing allele across log BMI (primary), raw BMI, rank-inverse-normal BMI and the flattening scale (**Extended Data Fig. 9**) using HC0 standard errors. The common relative interaction κ = δ/β, modifier-predicted tilt fractions, and random split-half cross-fitted correlation between interaction residuals and residual tilt (2,000 lead-level bootstraps) are detailed in Supplementary Methods.

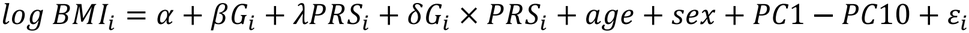

#### Trait survey

Stage 1 was run across additional quantitative UK Biobank traits (45 quantiles, HapMap3 variants, pooled covariance; height, log CRP and log triglycerides included LOCO as a covariate), log-transforming where Shapiro–Francia normality improved. After excluding assay-censored or heavily tied traits (Supplementary Methods), 19 survey traits plus log BMI and height-adjusted weight formed the 21 analyses in **Supplementary Table S5**. For diabetes-excluded HbA1c (n = 420,416), participants with baseline doctor-diagnosed non-gestational diabetes or insulin use (n = 23,450) were removed and Stage 1 was run on raw HbA1c without LOCO.

Biological dissection of two-dimensional survey traits used UK Biobank application 81499 phenotypes and covariates (age, sex and genetic PC1–PC10) intersected with each trait’s European Stage 1 sample. Lead dosages were extracted from imputed BGEN files and aligned to the trait-increasing allele. Binary outcomes (recorded liver disease for ALT, 13,882 cases among 441,106 participants; self-reported cholesterol-lowering medication for LDL, 76,089 users among 440,443; COPD for FEV1/FVC; gout for urate) were tested by Firth-fallback logistic regression in plink2.

Modifier interactions with standardised BMI (ALT, n = 439,662; log CRP, 389 leads), sex (log urate) and ever-smoking (FEV1/FVC, n = 344,396), and the quadratic dosage term (g − 1)² adjusted for additive dosage (log bilirubin, 183 leads, n = 439,432), were fitted with heteroscedasticity-robust (HC0) standard errors. For LDL, 45-quantile profiles at the same 230 leads were re-estimated after excluding participants reporting cholesterol-lowering medication (n = 364,354) to compare asymmetry beyond shift and spread at the same Bonferroni threshold. Full UK Biobank field codes, ICD-10 definitions, trait-exclusion criteria and stratified sensitivity notes are provided in Supplementary Methods.

## Data availability

This research was conducted using the UK Biobank Resource under application number 81499. Individual-level genotype and phenotype data are available to eligible researchers through the UK Biobank access process (https://www.ukbiobank.ac.uk/use-our-data/apply-for-access/). Selected variant-level estimates, covariance summaries and figure source data are available at https://github.com/gushamilton/gmoq-paper-code.

## Code availability

The G-MoQ Python and R packages are available at https://github.com/gushamilton/GMoQ (v0.8.1). The paper analysis scripts, selected aggregate results and figure source data are available at https://github.com/gushamilton/gmoq-paper-code.

## Data Availability

All data referred too in the manuscript is available via UK Biubank,

https://www.ukbiobank.ac.uk/news/why-gp-patient-data-should-excite-us-all/?utm_source=Bluesky&utm_medium=social&utm_campaign=GPdata

## Acknowledgements

We thank the UK Biobank participants and staff. This research was conducted using the UK Biobank Resource under application number 81499.

## Author contributions

Fergus Hamilton and Michel G. Nivard conceived the study. Guillaume Butler-Laporte, Fernando Pires Hartwig, Gibran Hemani, Kate Tilling and George Davey Smith contributed to study design, interpretation and writing of the manuscript.

## Supplementary materials

Supplementary Methods, Supplementary Notes 1–3 and Supplementary Figures S1–S6 are provided in the Supplementary Information. **Supplementary Tables S1–S8** are provided in the accompanying Excel workbook.

**Extended Data Fig. 1.**
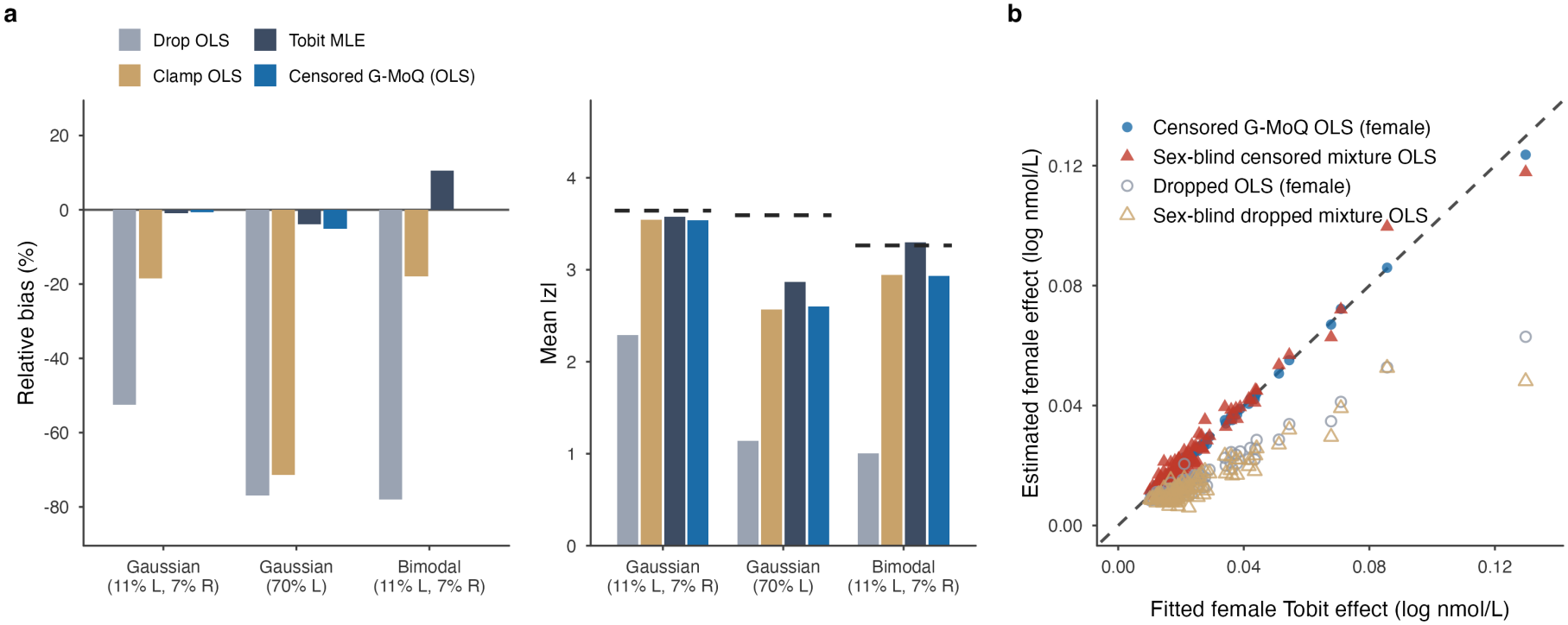
Limit-of-detection censoring in G-MoQ agrees closely with fitted Tobit estimates without iterative per-variant fitting. **a,** Simulation benchmark (200 replicates per scenario, n = 20,000, true β = 0.04) comparing relative bias (left) and mean absolute z statistic (right) across double-censored Gaussian (11% left, 7% right), heavily left-censored Gaussian (70% left), and double-censored bimodal (11% left, 7% right) distributions; dashed horizontal bars mark uncensored oracle ordinary least squares. **b,** UK Biobank female log testosterone across 97 female lead variants (199,546 observed and 37,037 left-censored women below 0.35 nmol/L, 15.7% censored), comparing sex-stratified and sex-blind G-MoQ estimators against fitted female Tobit estimates (dashed identity line; censored G-MoQ slope = 0.992, Pearson r = 0.9996; dropped OLS slope = 0.578; sex-blind censored mixture slope = 1.002, r = 0.995).

**Extended Data Fig. 2.**
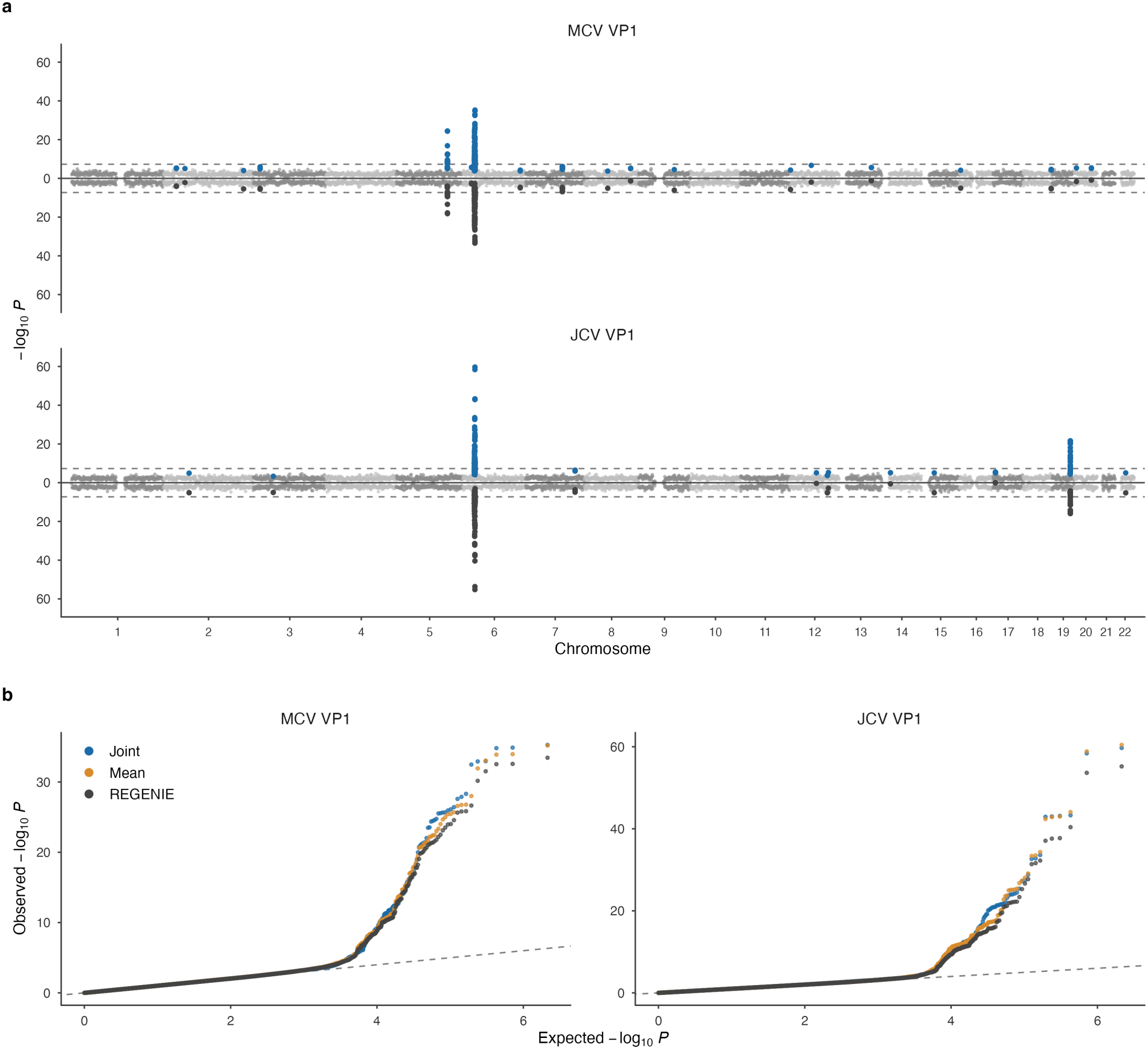
Genome-wide associations with JC and Merkel cell polyomavirus VP1 antibody levels. UK Biobank log MFI; n = 9,145 participants and 1,071,464 variants. G-MoQ Stage 2 is ordinary least squares with the pooled Stage 1 covariance (Methods). **a,** Manhattan plots of the G-MoQ joint Hotelling test of the three mixture parameters (above the axis) and REGENIE on log MFI (below), for MCV VP1 (top) and JCV VP1 (bottom). Grey points, the largest −log₁₀ P in each 1-Mb bin; coloured points, individual variants with joint P < 10⁻⁵, shown on both sides. Dashed lines, P = 5 × 10⁻⁸. **b,** Quantile–quantile plots of the joint test, the G-MoQ mean-effect test and REGENIE; each point is one quantile of the observed P-value distribution; dashed line, identity. Genomic inflation factors (λ, median): MCV VP1, joint 1.009, mean 1.020, REGENIE 1.020; JCV VP1, joint 1.000, mean 0.995, REGENIE 0.993. Counting loci within 500 kb, the joint and mean tests and REGENIE find the same 5 MCV VP1 and 4 JCV VP1 loci, with none unique to either method. P values are unadjusted for multiple comparisons. JCV, JC polyomavirus; MCV, Merkel cell polyomavirus; MFI, mean fluorescence intensity; VP1, viral capsid protein 1.

**Extended Data Fig. 3.**
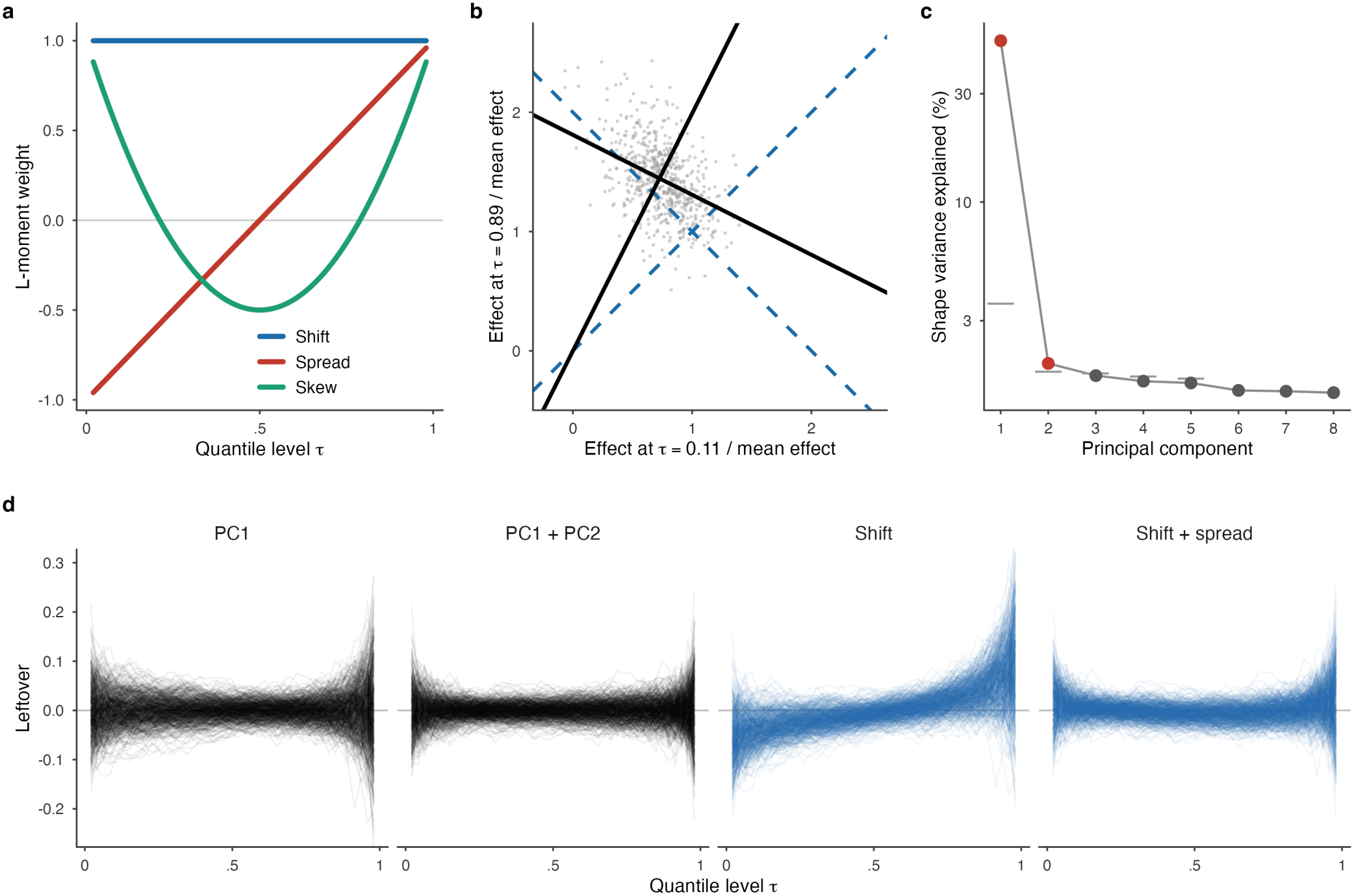
Moment and principal-component descriptions of BMI lead-variant profiles. Log BMI; 639 lead variants (BMI-increasing allele), each Stage 1 profile divided by the lead’s mean effect; n = 461,320. **a,** L-moment weight curves for shift (1), spread (2τ − 1) and skew (6τ² − 6τ + 1): the average of a profile multiplied by a curve gives that moment. **b,** Effect at τ = 0.89 against effect at τ = 0.11, each over the mean effect; each point is one lead. Blue dashed lines are the moment axes (pure shift through (1, 1) and pure spread orthogonal to it) and black lines the principal axes of the cloud; the first lies 18° above the shift axis. **c,** Share of shape variance explained by each principal component of the whitened unit-length profiles (log scale) against the 95th percentile of a parallel-analysis null (ticks); red, the 2 components above the null. **d,** What is left of each lead’s unit-length profile after fitting PC1, PC1 + PC2, shift, and shift + spread (4.3%, 2.4%, 9.4%, 2.8% of total squared length; unwhitened, so not comparable with the whitened shares). The second component is compared across traits in Fig. 6b.

**Extended Data Fig. 4.**
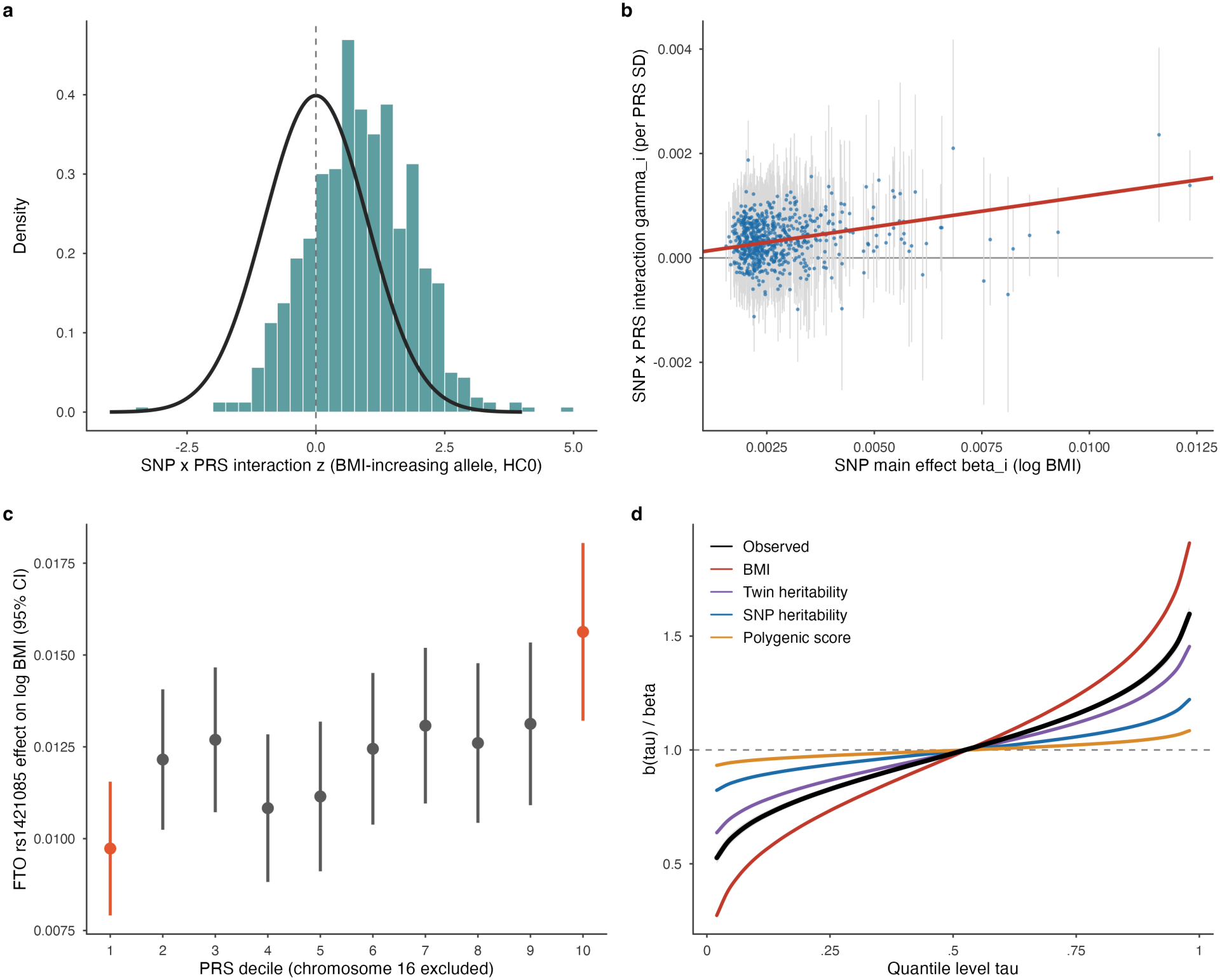
BMI variant effects grow with polygenic background. Log BMI, 639 lead variants aligned to the BMI-increasing allele; n = 461,320. For each lead, log BMI was regressed on the variant, a polygenic score excluding that variant’s chromosome, their interaction, age, sex and ten genetic principal components, with heteroscedasticity-robust standard errors. **a,** Distribution of the interaction z statistic against the standard normal null; interactions are positive at 81% of leads. **b,** Interaction against main effect per lead, with 95% confidence intervals; the red line is the common relative interaction κ = 0.119 (95% confidence interval 0.109 to 0.130). **c,** Effect of the FTO lead rs1421085 on log BMI by decile of the polygenic score, with 95% confidence intervals; the top decile effect is 1.61 times the bottom (95% confidence interval 1.26 to 2.05). **d,** The common tilt of the lead profiles, observed and as predicted if each allele’s effect grew with a modifier correlated with BMI, for four candidate modifiers. The fitted fractions of the observed tilt are 1.53 for BMI, 0.76 for twin heritability (0.5), 0.37 for SNP heritability (0.244) and 0.14 for the measured polygenic score. Amplification by polygenic background is one reading of these results; a convex measurement scale and environments correlated with genetic liability predict the same pattern.

**Extended Data Fig. 5.**
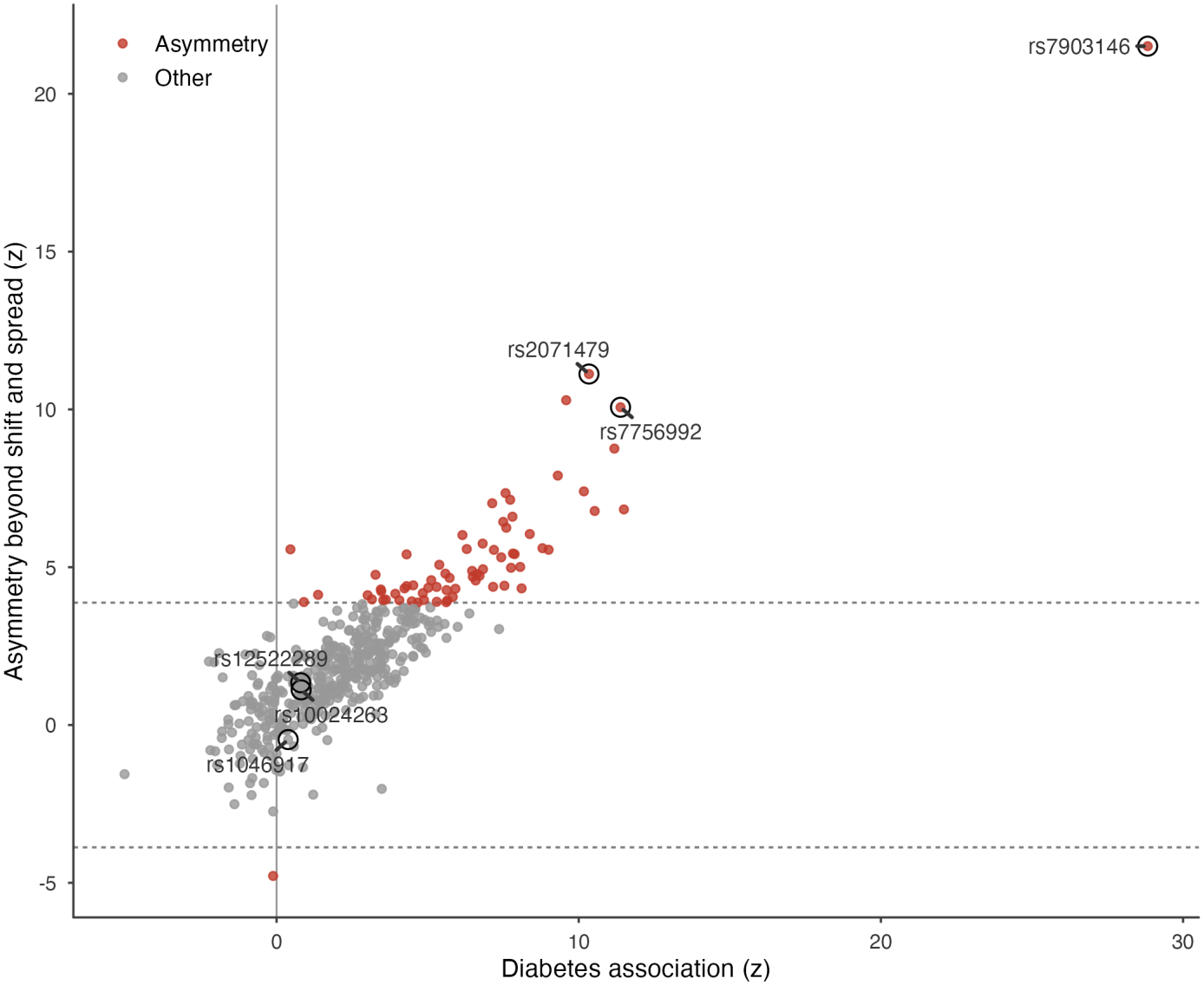
Asymmetry beyond shift and spread in HbA1c lead variants against their association with diabetes. Each point is one of 472 lead variants for log HbA1c (HbA1c-increasing allele; n = 441,144 participants). The vertical axis is the z statistic for asymmetry beyond shift and spread, the third L-moment of the residual after a least-squares fit of shift and spread to the lead’s quantile-effect profile (Methods); the horizontal axis is the z statistic for association with diabetes (logistic regression; 20,728 cases, 420,416 controls). Dashed lines mark the two-sided Bonferroni threshold for asymmetry (P = 0.05/472); Asymmetry, leads beyond it; circled and labelled points are the six leads shown in Fig. 6c. Of the 69 leads with asymmetry beyond shift and spread, 58 (84%) were associated with diabetes at two-sided P < 0.05/472, against 51 (13%) of the other 403; Spearman correlation of the two z statistics, ρ = 0.81. In a separate analysis of the 420,416 participants without diabetes, 4 of these 69 leads retained the asymmetry. Both tests are two-sided and Bonferroni-corrected for the number of leads. HbA1c, glycated haemoglobin.

**Extended Data Fig. 6.**
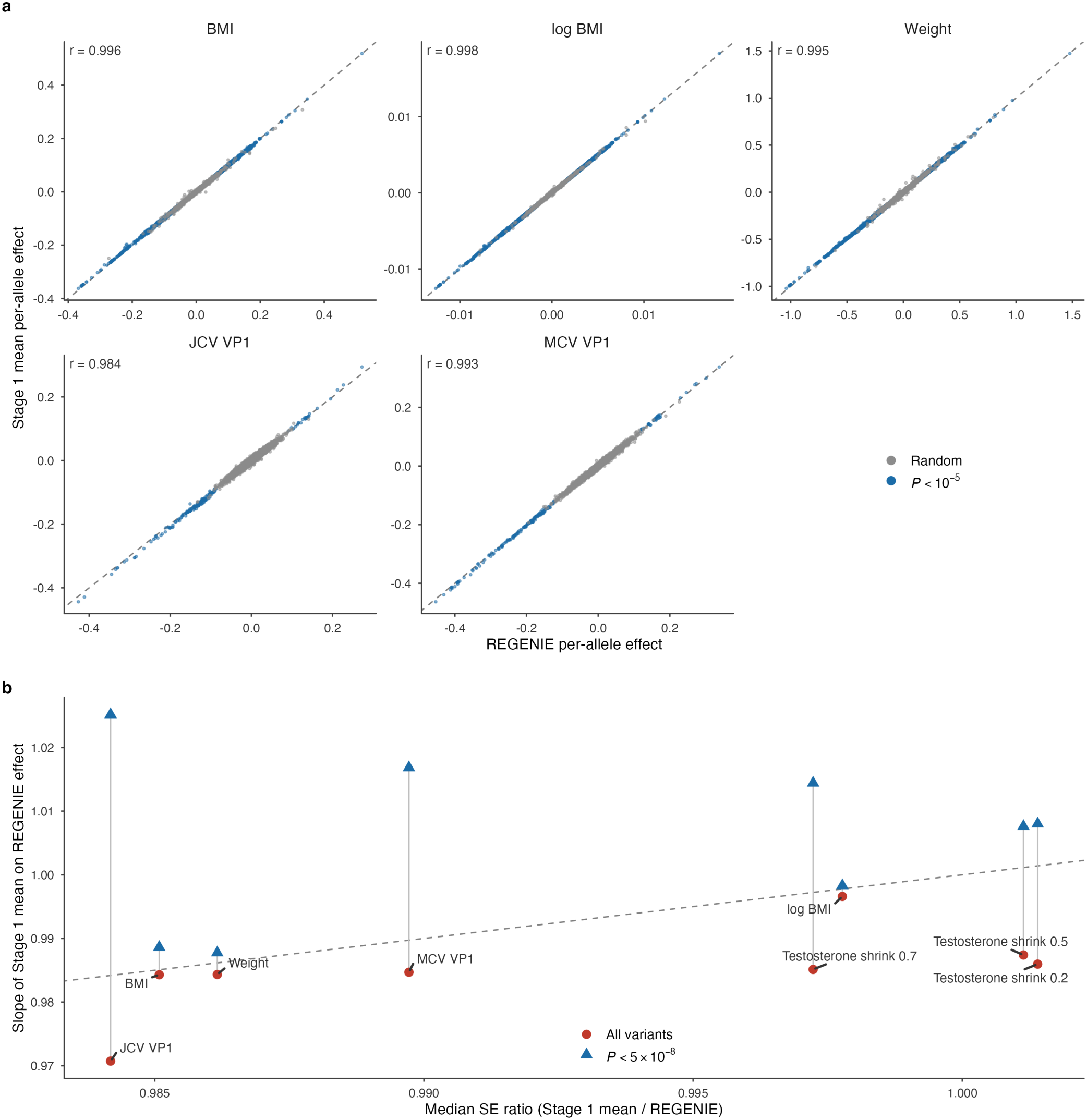
Agreement of the Stage 1 mean effect with the REGENIE effect. The Stage 1 mean effect (W = 1) is the unweighted average of the 45 quantile effects; REGENIE was run in the same participants with the same covariates (Methods). **a,** Each point is a variant: 5,000 randomly sampled variants (grey) and every variant with REGENIE P < 10⁻⁵ (blue; BMI 31,911, log BMI 33,226, weight 31,875, JCV VP1 205, MCV VP1 237). Dashed line, identity; r, Pearson correlation over all tested variants (1,200,240 for BMI and weight traits, 1,071,464 for VP1). **b,** Each pair of points is one trait: the least-squares slope of the Stage 1 mean effect on the REGENIE effect over all variants (circles) and over variants with REGENIE P < 5 × 10⁻⁸ (triangles; grey segment joins the two), against the median ratio of the two standard errors; testosterone is shown at three shrinkage settings (Methods). Dashed line, identity. All-variant slopes (0.971–0.997) follow the SE ratio (0.984–1.001; JCV VP1 slope 0.971, SE ratio 0.984); slopes at P < 5 × 10⁻⁸ are 0.988–1.025. Testosterone with no shrinkage (not shown) has an all-variant slope of 1.18 with SE ratio 1.20, and a slope of 0.980 at P < 5 × 10⁻⁸. BMI, body mass index; JCV, JC polyomavirus; MCV, Merkel cell polyomavirus; SE, standard error; VP1, viral capsid protein 1.

**Extended Data Fig. 7.**
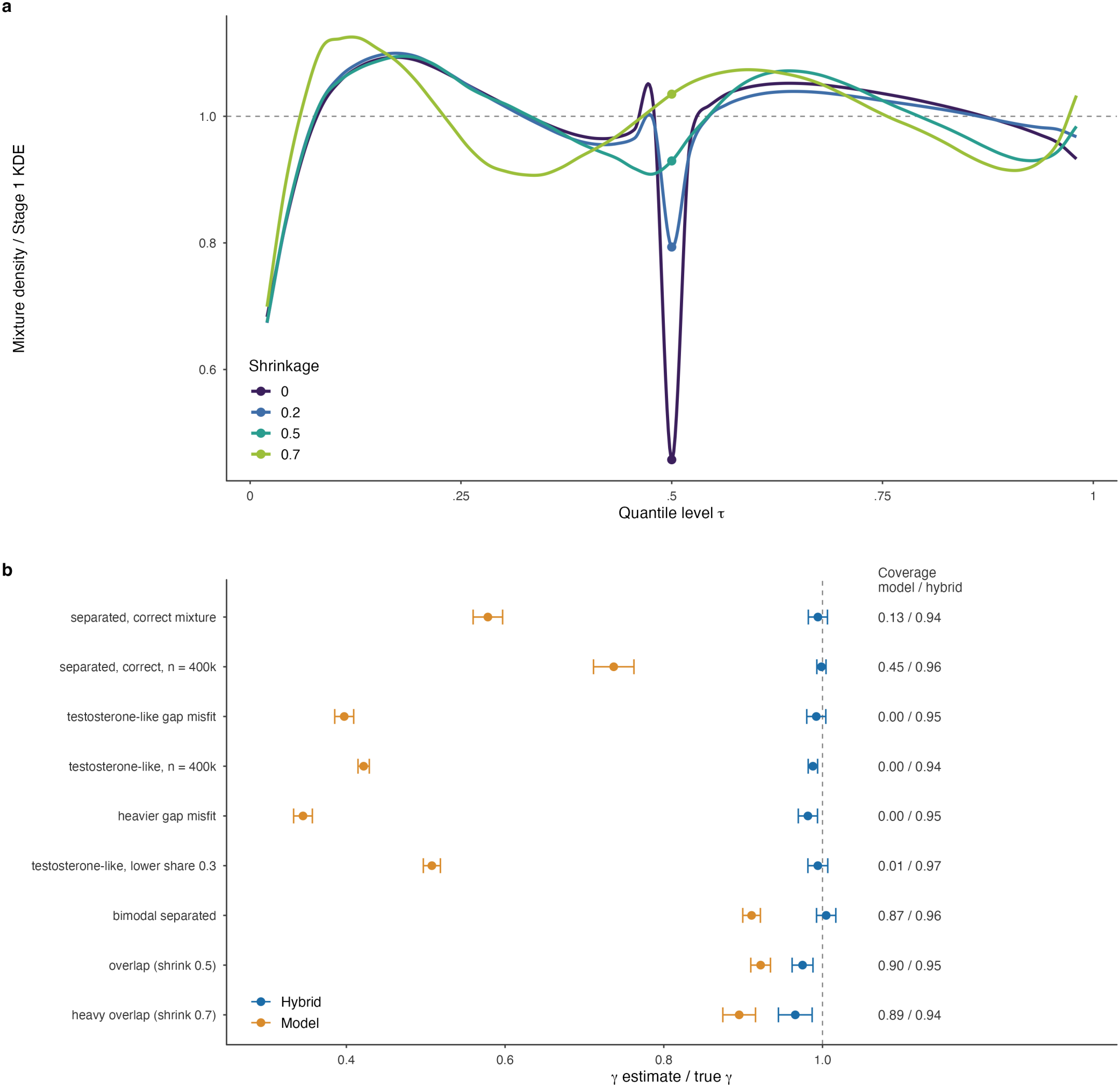
Recovery of the membership effect under the model and hybrid weight designs. The model design divides every Stage 2 weight column by the fitted mixture density; the hybrid design divides the membership (γ) column by the Stage 1 KDE instead (Methods). **a,** Fitted mixture density over the Stage 1 KDE at 45 quantile levels for testosterone (n = 399,710), with no shrinkage and at three degrees of shrinkage; each line is one degree of shrinkage and the dashed line marks equality. At τ = 0.5 (points), between the modes, the ratios are 0.46 (no shrinkage), 0.79 (0.2), 0.93 (0.5), 1.03 (0.7). **b,** Mean γ estimate over its true value for a variant affecting only membership, in nine simulated scenarios (400 replicates each; n = 100,000 unless stated), with 95% Monte Carlo confidence intervals; the right-hand column gives the coverage of nominal 95% confidence intervals under each design. The ratio is 0.35–0.92 under the model design and 0.97–1.00 under the hybrid design. In the 7 separated scenarios, the effect of a variant acting only on the narrower, upper component is overestimated by 2.2–5.9% under the hybrid design and 2.0–5.8% under the model design. KDE, kernel density estimate.

**Extended Data Fig. 8.**
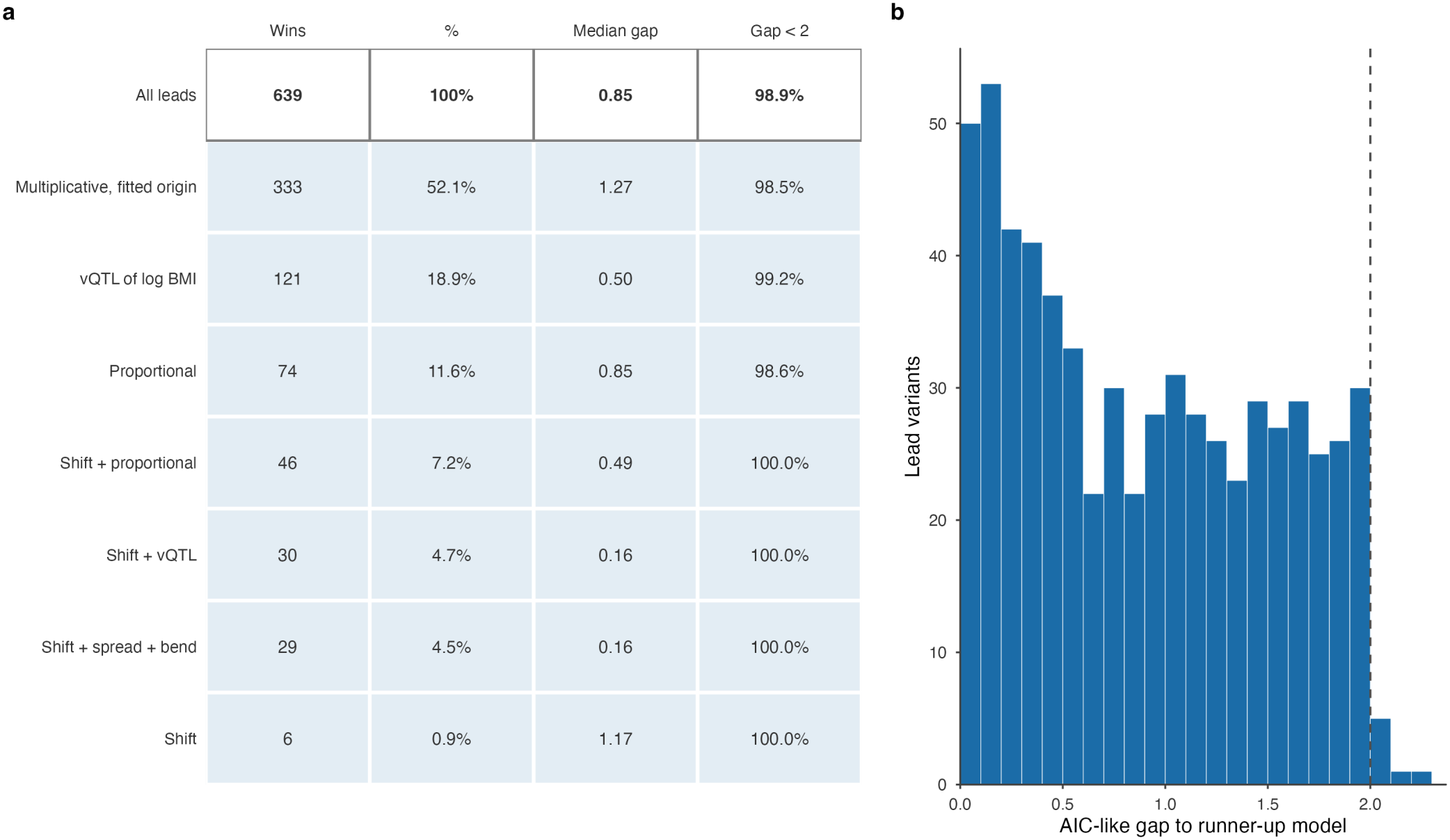
Per-lead model selection for BMI lead variants. Each of the 639 BMI lead variants was fitted to log BMI with seven models of its Stage 1 quantile-effect profile, by ordinary least squares with the pooled Stage 1 covariance, and scored by an AIC-like criterion using the full covariance (Methods). **a,** Per winning model: the number of leads it wins (Wins) and their share (%); the median AIC-like gap from the winner to the runner-up (Median gap); the percentage of its wins with a gap below 2 (Gap < 2). Top row, all leads. **b,** Distribution of the gap across the 639 leads; bars, leads per 0.1-unit bin; dashed line, a gap of 2. 98.9% of leads (632 of 639) have a runner-up within 2 units, so the winning model need not identify the mechanism (Fig. 4b); near-ties mostly pair a model with its own one-parameter extension. AIC, Akaike information criterion; BMI, body mass index; vQTL, variance quantitative trait locus.

**Extended Data Fig. 9.**
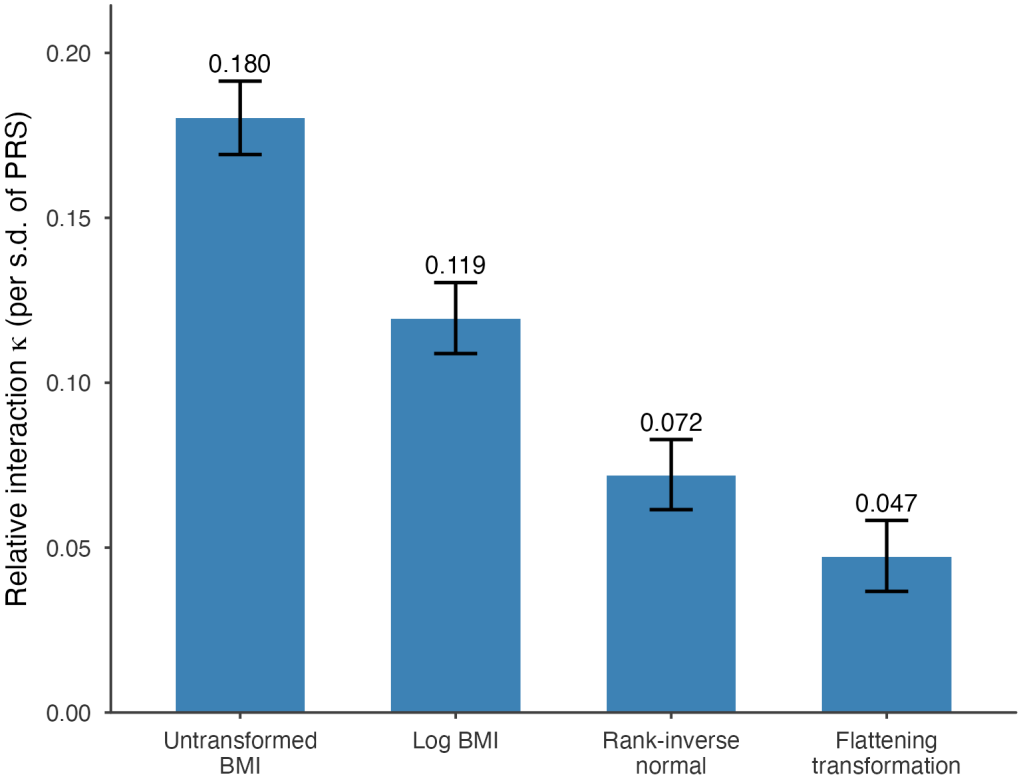
Interaction of BMI lead variants with the BMI polygenic score under four transformations of BMI. Each bar is the common relative interaction κ = δ/β across the 639 BMI lead variants (BMI-increasing allele; n = 461,320), where β is a variant’s main effect and δ its interaction with a polygenic risk score (PRS) per standard deviation of the score, estimated with a score that excludes the variant’s chromosome, on untransformed BMI, log BMI, rank-inverse-normal BMI and the implied flattening transformation, under which the leads’ common quantile-effect profile is a pure shift (Methods). Error bars are 95% bootstrap confidence intervals over leads; per-lead regressions used heteroskedasticity-robust standard errors. κ is 0.180 on untransformed BMI, 0.119 on log BMI, 0.072 on rank-inverse-normal BMI and 0.047 under the implied flattening transformation. No statistical tests are shown. BMI, body mass index; PRS, polygenic risk score; s.d., standard deviation.

