## Supplementary Files for "Dissecting complex distributional genetic effects with the Genomic Method of Quantiles"

### Supplementary Information for: Dissecting complex genetic effects and phenotype scale with the Genomic Method of Quantiles


Fergus Hamilton[1,2], Guillaume Butler-Laporte[5], Fernando Pires Hartwig[1,4], Gibran Hemani[1,3], Kate Tilling[1,3], George Davey Smith[1,3], Michel G Nivard[1,3]

[1] MRC Integrative Epidemiology Unit, University of Bristol, Bristol, UK

[2] Microbiology Department, University Hospitals Bristol NHS Trust, UK

[3] Population Health Sciences, Bristol Medical School, University of Bristol, Bristol, UK

[4] Postgraduate Program in Epidemiology, Federal University of Pelotas, Pelotas, Brazil

[5] Department of Medicine, McGill University, and Lady Davis Institute for Medical Research, Montreal, Canada


This document contains Supplementary Methods, Supplementary Notes 1–3 and Supplementary Figures S1–S6. **Extended Data Figs. 1–9** are included with the main manuscript, and **Supplementary Tables S1–S8** are provided in the accompanying Excel workbook.

### Contents



#### Supplementary Methods

- Supplementary Method 1. Stage 1 grid, LOCO checks and Stage 2 conditioning
- Supplementary Method 2. Testosterone censoring benchmark and genome-wide scans
- Supplementary Method 3. Candidate BMI models, nested calibration and PRS tilt
- Supplementary Method 4. Heterogeneity, HbA1c matching and scale comparisons
- Supplementary Method 5. Trait exclusions, UK Biobank dissection codes and strata

#### Supplementary Notes

- Supplementary Note 1. Simulation studies
- Supplementary Note 2. Weight density in mixture models
- Supplementary Note 3. FUT2 level shift and thresholded serostatus analyses

#### Supplementary Figures

- Supplementary Figure S1. Identity of Stage 1 G-MoQ and independently fitted ordinary RIF–OLS regressions.
- Supplementary Figure S2. Computational cost of Stage 1 G-MoQ and ordinary RIF–OLS on matched workloads.
- Supplementary Figure S3. Accuracy and calibration of Stage 2 estimates against their population projection targets.
- Supplementary Figure S4. G-MoQ Stage 2 and direct mixture maximum likelihood on simulated two-component mixtures.
- Supplementary Figure S5. Computational cost of G-MoQ and direct mixture maximum likelihood under the two-component mixture model.
- Supplementary Figure S6. Pooled and 1,000-block jackknife covariance across sample size and minor allele frequency.

#### Supplementary Tables (Excel workbook)

- Supplementary Table S1. Design of the simulation studies.
- Supplementary Table S2. Numerical results of the simulation studies.
- Supplementary Table S3. Testosterone mixture components against sex-stratified reference GWAS, by phenotype and mixture weight design.
- Supplementary Table S4. Lead variants for JC polyomavirus and Merkel cell polyomavirus VP1 antibody levels.
- Supplementary Table S5. Trait survey and transformation.
- Supplementary Table S6. Moments, polygenic-score interaction and model scores of the 639 BMI lead variants.
- Supplementary Table S7. Cohorts and variant counts for all traits with a Stage 1 quantile GWAS.
- Supplementary Table S8. Software and versions.

### Supplementary Methods

#### Supplementary Method 1. Stage 1 grid, LOCO checks and Stage 2 conditioning

All primary scans used $T = 45$ equally spaced quantiles ($\tau = 0.02$–$0.98$) to balance tail/valley coverage against quadratic growth of $\Sigma 0$. Including REGENIE LOCO as a covariate reproduced no-LOCO profiles (mean per-lead $r = 0.998$; chromosome-level $\Sigma 0$ agreed within 0.1% for BMI and 1.2% for antibodies), whereas subtracting LOCO altered profiles ($r = 0.906$). In Stage 2, weights $Wtj = -(\partial F/\partial \theta j)/f$ are built via make_weights_generic (analytic, automatic or central finite-difference gradients) after checking design identities. Joint tests require full column rank of $W$, reciprocal condition number $\geq 10^{-12}$ and $v > k$; whitened PCA inverts the common across-chromosome covariance on eigenvalues $> 10^{-10}$ times the largest (numerical rank 34/45 for height).

#### Supplementary Method 2. Testosterone censoring benchmark and genome-wide scans

Values below the 0.35 nmol/L assay limit carry UK Biobank reportability code 2 (below limit after correction) or code 4 (below limit at assay). The 97-lead female benchmark ($n = 436{,}895$; 236,583 women: 199,546 numerical, 37,037 code 4; 40- and 42-quantile grids) compared censored G-MoQ against fitted Tobit regressions (clean optimiser exit at 7/97 leads; slope 0.992, $r = 0.9996$ across all 97 returned estimates; dropping censored rows gave slope 0.578 vs Tobit and 0.584 vs censored G-MoQ). The genome-wide comparison ($n = 437{,}647$; 237,334 women; codes 2 and 4 placed 1.5 log units below log 0.35; grids 0.180–0.992 female, 0.110–0.985 pooled) recovered 147 of 151 female censored G-MoQ loci within 1 Mb (188 female-component loci total); the 83-locus comparison (221,995 women) used an 18th-percentile threshold. Simulations (**Extended Data Fig. 1a**) used an interior reflection-corrected density, 35- or 25-point uncensored grids and analytic Brownian-bridge covariance.

#### Supplementary Method 3. Candidate BMI models, nested calibration and PRS tilt

Seven models were fitted on a shifted log-normal baseline (origin $c$, log-scale location $m$ and s.d. $s$, dosage $G$): additive shift ($Y + \beta AG$), multiplicative above $c$ ($\exp(\beta MG)$), proportional ($c = 0$), joint additive + multiplicative, log-scale location + variance, full three-parameter shifted log-normal, and model-free level/tilt/bend. Because OLS minimises unweighted loss while $Q$ weights by $\Sigma 0^{-1}$, nested $\Delta Q$ follows a chromosome-specific weighted sum of $\chi^2_1$ variables rather than $\chi^2_1$. Equal-rank comparisons (**Fig. 4c**) were calibrated against 20,000 mean-matched Gaussian draws (570/639 raw-shift rejections on log BMI, 575/639 on raw BMI; reverse at 1 lead each). For BMI × PRS, predicted profiles under BMI, heritability-scaled genetic background and the measured PRS were projected onto the common tilt, and split-half cross-fitting correlated interaction residuals in one half with PRS-referenced tilt residuals in the other (2,000 lead bootstraps).

#### Supplementary Method 4. Heterogeneity, HbA1c matching and scale comparisons

Between-lead heterogeneity fitted $Si = \rho iLi + ei$, $\rho i \sim (r, \tau h^2)$, on an orthonormalised shift/spread/bend basis (unit-SE scaling) with iteratively reweighted estimation of $r$, Cochran $Q$ ($\chi^2_{n-1}$), 2,000 lead bootstraps, and simulated 80%-power detection floors. For **Fig. 6c**, the three diabetes-associated HbA1c leads (one per 1 Mb, $P < 0.05/472$) with largest positive skew beyond shift and spread were matched without replacement to unskewed leads ($|z| < 1.96$) closest in log absolute mean-effect z, and fitted by least squares to a constant shift (top) or upper-component membership of a blind two-component skew-normal mixture (bottom, model-density weights). Box–Cox normalising powers maximised normal probability-plot correlation over 193 quantiles ($\tau$ = 0.02–0.98, grid −5 to 5, step 0.01); SIQReg comparisons used conquer (Gaussian kernel, bandwidth $((p + \log n)/n)^{(2/5)}$) at $\tau$ = 0.1–0.9 over the same grid.

#### Supplementary Method 5. Trait exclusions, UK Biobank dissection codes and strata

Survey exclusions removed lipoprotein(a) (10.2% below, 7.0% above reportable limits), eosinophil count (mass point), and platelet distribution width, waist circumference and red cell distribution width (>2% at one value and >20% lead lack of fit at $P < 0.05$; across traits, lack of fit tracked largest tie, $r = 0.67$); vitamin D and raw triglycerides were not carried forward. Dissection endpoints (Firth-fallback logistic regression in plink2, application 81499) used ICD-10 K760/K758 (5,718 cases), First Occurrence K76 (field 131670; 12,670), K74 (field 131666/ICD-10 K74; 2,425) and composite recorded liver disease (13,882; 12,740 excluding K70) for ALT; self-reported cholesterol-lowering medication (fields 6177/6153 code 1; 76,089 users) for LDL; COPD (J44; 13,053) and ever-smoking (field 20116 codes 1–2 vs 0; n = 344,396) for FEV1/FVC; gout (M10; 8,644) for urate; and quadratic dosage $(g - 1)^2$ for bilirubin (n = 439,432). Exploratory stratified runs (medication-free LDL, n = 364,354; never/ever-smoker FEV1/FVC, n = 184,580/159,816; female/male urate, n = 238,902/201,833; CRP ≤ 10 mg/L, n = 422,195) constructed the parallel-analysis null after unit-normalising profiles with type-7 quantiles; main-text inferences therefore rest on direct modifier interactions and per-locus LDL profiles.

### Supplementary Notes

#### Supplementary Note 1. Simulation studies

We asked four questions by simulation. Does Stage 1 reproduce separately fitted recentred influence function (RIF) regressions exactly, and at what cost? Does Stage 2 recover genetic effects on location, dispersion and mixture parameters without bias and with calibrated standard errors? Do Stage 2 mixture estimates agree with direct mixture maximum likelihood, at what cost? And is the pooled Stage 1 covariance adequate for rare variants and at the component separations of the mixtures analysed in the main text? We answered them in eight studies, designed and reported in the ADEMP framework (aims, data-generating mechanisms, estimands, methods compared and performance measures; Morris, T. P., White, I. R. & Crowther, M. J. Stat. Med. 38, 2074–2102 (2019)). **Supplementary Table S1** gives the design of every study and **Supplementary Table S2** its numerical results. Studies 1–7 are shown in **Supplementary Figs. S1–S6** and study 8, on mixture weight designs, in **Extended Data Fig. 7** and Supplementary Note 2.

Every Stage 1 analysis used the 45 equally spaced quantile levels $\tau$ = 0.02, …, 0.98 of the empirical analyses. Standard errors were computed from the pooled Stage 1 covariance and, for comparison, from a delete-block jackknife with 1,000 blocks of individuals assigned at random; the two share point estimates.

##### *Estimand*

Stage 2 is a first-order (linear) map from quantile effects to model parameters. For a generating effect that changes the population quantiles by the vector $q$, its estimand is therefore the population projection target

$$\theta^* = (W'W)^{-1}W'q, \tag{1}$$

where $W$ is the model's weight matrix at the baseline distribution. $\theta^*$ differs from the generating effect by the error of the linearisation, which is of second order in the effect size; this difference is not estimation bias, and bias was measured against $\theta^*$ (studies 3, 6 and 7). In study 4 each method was compared with its own known target, the quantity that method estimates.

##### *Performance measures and Monte Carlo error*

We report bias, as a fraction of the root mean square error (RMSE) or of the empirical standard deviation of the estimates; the ratio of the mean standard error to the RMSE or empirical standard deviation; and the coverage of nominal 95% confidence intervals. The Monte Carlo standard error of a coverage $p$ estimated from $R$ replicates is $\sqrt{(p(1 - p)/R)}$: 0.007 for 1,000 replicates and 0.015 for 200. The figures show 95% Monte Carlo intervals (±1.96 Monte Carlo standard errors), and **Supplementary Table S2** gives the Monte Carlo standard error of every coverage.

##### *Stage 1 identity and cost (studies 1 and 2)*

On one simulated dataset of 400,000 individuals and 1,000 variants, the 45,000 Stage 1 coefficients differed from separately fitted ordinary RIF–OLS regressions by floating-point rounding only (mean difference $3.7 \times 10^{-16}$, root mean square $2.8 \times 10^{-14}$; **Supplementary Fig. S1**). Pooled standard errors agreed to within 0.01% (mean ratio 1.000003, s.d. $1.3 \times 10^{-4}$). Jackknife standard errors agreed on average (mean ratio 1.00015) but individually scattered with s.d. 0.023, the sampling noise of a 1,000-block jackknife. At $N = 400,000$ and 1,000 variants, Stage 1 with pooled covariance took 171 s end to end (6.7 s to fit with standard errors) against 560 s (360 s to fit) for ordinary RIF–OLS, on one thread, at a higher peak memory (6.3 against 3.5 GiB; **Supplementary Fig. S2**).

##### *Stage 2 recovery (study 3)*

Normal phenotypes with an effect on location, dispersion or both, and two-component normal mixtures with an effect on the lower-component location, were simulated at $N = 400,000$ with minor allele frequency 0.3 and per-allele effects drawn from $U(-0.1, 0.1)$, for 1,000 variants per scenario. Estimates were unbiased for their projection targets: |bias| was at most 0.08 of the RMSE in every scenario and parameter, within 2.6 Monte Carlo standard errors (the largest for the dispersion effect alone). Mean standard errors were 0.96–1.02 of the RMSE and 95% coverage was 0.942–0.961 (Monte Carlo standard error 0.007), with pooled and jackknife covariance alike (**Supplementary Fig. S3**).

##### *Mixture Stage 2 against direct mixture maximum likelihood (studies 4 and 5)*

Two-component mixtures were simulated at $N = 10,000$, 50,000 and 400,000, with 20 replicate panels of 100 variants (minor allele frequency 0.3) per sample size and per-allele effects on the lower-component location drawn from $U(-0.1, 0.1)$. Each panel was analysed by G-MoQ (Stage 1 followed by mixture Stage 2) and by direct mixture maximum likelihood with six starting values per variant. Both methods had negligible bias, within 1.8 Monte Carlo standard errors for every parameter and sample size, and their errors were of similar size; mean standard errors were 0.77–1.39 of the RMSE for both methods, a ratio that 20 panels estimate only to about ±16% (**Supplementary Fig. S4**a,b). A panel of 100 variants took 1.3 s against 45 s at $N = 10{,}000$ and 45 s against 1,330 s at $N = 400{,}000$ (medians of three panels); the G-MoQ time covers the whole procedure and mostly reflects the one-off fit of the baseline mixture (**Supplementary Figs. S4d** and S5). From the per-variant costs, 1.2 million variants at $N = 400{,}000$ would take 2.45 CPU-hours for G-MoQ Stages 1 and 2 against 4,219 CPU-hours for direct mixture maximum likelihood, and Stage 2 alone, given the Stage 1 output, 7.0 s (**Supplementary Fig. S5d**). A separate in-memory Stage 2 scan of 1.2 million tiled variant columns took 6.18 s.

##### *Rare variants (study 6)*

Normal phenotypes with no genetic effect or a dispersion effect ($c = 0.1$) were simulated at $N = 10{,}000$, 50,000 and 400,000 and minor allele frequency 0.05, 0.01 and 0.001, with 200 replicates per cell, and analysed with the Stage 2 location and dispersion model under both covariances. Mean standard errors were 0.87–1.09 of the empirical standard deviation and 95% coverage was 0.91–0.975 across cells (Monte Carlo standard error 0.011–0.020; **Supplementary Fig. S6**). Neither covariance is automatically calibrated at minor allele frequency 0.001 in small samples, where few carriers of the minor allele inform the estimate.

##### *Standard errors at the empirical mixture separations (study 7)*

Mixture parameters become harder to estimate as components overlap, so we checked pooled standard errors at the separations of the empirical mixtures. Two-component normal mixtures (component s.d. 1) were simulated with the separations (1.81–5.89 within-component s.d.) and upper-component proportions (0.43–0.48) of the four testosterone phenotypes and the two antibody traits, at $N = 10{,}000$ (and 400,000 for the testosterone geometries), minor allele frequency 0.3 and 0.05, under no effect and under an upper-component shift sized for $|z| \approx 5$, with 200 replicates in each of 40 cells. Pooled and jackknife standard errors were also compared in the empirical fits. Under the null, 95% coverage was 0.925–0.985 for both covariances (Monte Carlo standard error 0.015), and in the empirical fits the median ratio of pooled to jackknife standard errors was 1.000–1.001 for every case and parameter (**Supplementary Fig. S4c**; **Supplementary Table S2**). The one departure was for the upper-component location at $N = 10{,}000$ and minor allele frequency 0.05 under a true shift, where pooled standard errors were 6–10% smaller than jackknife ones. It appeared at every separation and disappeared at $N = 400{,}000$, so it reflects a large effect relative to the genotype information, not the overlap of the components.

#### Supplementary Note 2. Weight density in mixture models

Stage 2 converts quantile effects into effects on the parameters $\theta$ of a model through weights. For parameter $\theta_j$ the weight at quantile level $\tau$ is

$$W_j(\tau) = -(\partial F(q_\tau; \theta)/\partial\theta_j) / f(q_\tau), \tag{1}$$

where $F$ is the model's distribution function, $q_\tau$ the baseline quantile and $f$ a density evaluated at $q_\tau$. Stage 1, in turn, estimates the effect of a genotype $g$ on each quantile as

$$b(\tau) = -(\partial F(q_\tau)/\partial g) / \hat{f}(q_\tau), \tag{2}$$

where $\hat{f}$ is the kernel density estimate used to build the recentred influence function. The question is which density should divide each weight column. For a single-component model, and for the location parameters of a mixture, the answer does not matter as long as it is the model's own density: the location columns of a two-component mixture are then the component shares $P(k \mid q_\tau)$, which sum to 1 at every $\tau$, as they must for a shift common to both components. The membership column, $\pi(1 - \pi)(F_L - F_U)/f$ for upper-component proportion $\pi$ and component distribution functions $F_L$ and $F_U$, is different. It is a difference of distribution functions, and by equation (2) it has the magnitude of the Stage 1 output only if $f$ equals $\hat{f}$ at the quantile levels that carry the membership information.

In a well-separated mixture the fitted density can be badly wrong in the nearly empty gap between the components even when the fitted distribution function is accurate. For testosterone with no shrinkage, the fitted two-component skew-normal density was 0.46 times the Stage 1 kernel density at $\tau = 0.5$, where most of the membership information lies; after shrinking male values towards the female mean by $F = 0.2$, 0.5 and 0.7 the ratios were 0.79, 0.93 and 1.03 (**Extended Data Fig. 7a**). We therefore compared two designs. The model design divides every column by the fitted mixture density. The hybrid design keeps the model density for the location columns and divides only the membership column by the Stage 1 kernel density. For models without a membership column the two designs are identical.

##### *Simulation*

Two-component skew-normal mixtures were simulated in nine scenarios with 400 replicates each ($N = 100{,}000$, or 400,000 where stated; minor allele frequency 0.3; study 8 of **Supplementary Table S1**). Every replicate carried variants with effects on the lower-component location (0.055), the upper-component location (0.04), membership (−0.08 on the upper-component log-odds scale), all three, and both locations equally, plus 20 null variants. Stage 1 and the mixture fit were run as in the empirical analyses. The scenarios were a correctly specified separated mixture; a testosterone-like misfit of the density in the gap (fitted over true density 0.44 at the gap) and a heavier misfit; the misfit with the gap away from $\tau = 0.5$ (lower-component proportion 0.3); a bimodal separated mixture; and moderate and heavy overlap of the components, as after shrinkage. Supplementary Note **Table 1** and **Extended Data Fig. 7b** give the results for a variant that affects membership only.

**Supplementary Note Table 1. Simulation of the model and hybrid weight designs for a variant that affects membership only.** One row per scenario; 400 replicates each, $N = 100{,}000$ unless stated. Fitted density / true and kernel density / true: the fitted mixture density and the Stage 1 kernel density over the true density at $\tau = 0.5$, in the gap between the components except in the lower-proportion scenario. $\gamma$ ratio: mean estimate of the membership effect $\gamma$ over its true value. Leak: mean estimate of the lower-component location as a fraction of $\gamma$. Coverage: coverage of nominal 95% confidence intervals for $\gamma$ (Monte Carlo standard error about 0.011).

| Scenario | Fitted density / true | Kernel density / true | $\gamma$ ratio, model | $\gamma$ ratio, hybrid | Leak, model | Leak, hybrid | Coverage, model | Coverage, hybrid |
| --- | ---: | ---: | ---: | ---: | ---: | ---: | ---: | ---: |
| Separated, correct mixture | 1.42 | 2.20 | 0.58 | 0.99 | 0.33 | −0.01 | 0.13 | 0.94 |
| Separated, correct mixture, $N = 400{,}000$ | 1.61 | 1.91 | 0.74 | 1.00 | 0.20 | −0.01 | 0.45 | 0.96 |
| Testosterone-like gap misfit | 0.44 | 1.11 | 0.40 | 0.99 | 0.62 | 0.01 | 0.00 | 0.95 |
| Testosterone-like, $N = 400{,}000$ | 0.43 | 1.02 | 0.42 | 0.99 | 0.60 | 0.00 | 0.00 | 0.94 |
| Heavier gap misfit | 0.41 | 1.15 | 0.35 | 0.98 | 0.57 | 0.00 | 0.00 | 0.95 |
| Testosterone-like, lower proportion 0.3 | 0.99 | 0.90 | 0.51 | 0.99 | 0.67 | 0.00 | 0.01 | 0.97 |
| Bimodal, separated | 1.40 | 1.36 | 0.91 | 1.00 | 0.10 | 0.03 | 0.87 | 0.96 |

| Scenario | Fitted density / true | Kernel density / true | $\gamma$ ratio, model | $\gamma$ ratio, hybrid | Leak, model | Leak, hybrid | Coverage, model | Coverage, hybrid |
| --- | --- | --- | --- | --- | --- | --- | --- | --- |
| Moderate overlap (as F = 0.5) | 0.98 | 1.05 | 0.92 | 0.97 | 0.03 | 0.00 | 0.90 | 0.95 |
| Heavy overlap (as F = 0.7) | 1.04 | 1.01 | 0.89 | 0.97 | −0.01 | −0.04 | 0.89 | 0.94 |

Where the fitted density misrepresented the gap, the model design recovered 35–51% of a membership effect, leaked 57–67% of it into the lower-component location, and its 95% intervals almost never covered the truth. Its standard errors for membership were also too small in the separated scenarios (empirical s.d. of the estimate 1.6–5.8 times the pooled standard error), because the estimate tracked replicate-to-replicate noise in the fitted gap density. The hybrid design recovered membership in every scenario (mean estimate 0.97–1.00 of the truth; coverage 0.94–0.97), with empirical s.d. 0.92–1.10 times the pooled standard error for every parameter. Null variants were calibrated under both designs (s.d. of z 0.98–1.01). Two caveats apply. First, membership is informed mainly by the quantile level at the gap, so its absolute magnitude is set by the kernel density there, whereas its sign, its z statistic and the joint test hardly depend on the design. Second, in the seven separated scenarios both designs overestimated the effect of a variant acting only on the narrower, upper component, by 2.2–5.9% under the hybrid and 2.0–5.8% under the model design.

##### *Empirical consequence*

In the shrunk testosterone phenotypes the two designs agreed closely with each other: correlations of the component effects with the sex-stratified reference differed by at most 0.024 and genetic correlations by at most 0.006 (**Supplementary Table S3**). In testosterone with no shrinkage, the one case with a near-empty gap, the hybrid design raised the all-variant correlation with the reference from 0.794 to 0.963 for the female component and from 0.770 to 0.927 for the male component, and the genetic correlations from 0.926 to 0.999 and from 0.958 to 0.999. For membership, the slope of the membership effect on the GWAS of chromosomal sex rose from 0.44 under the model design to 0.96 under the hybrid design, while its correlation with that GWAS was 0.98 under both, as expected if the design changes the magnitude of the membership effect but not its sign or significance. We therefore report the hybrid design for every mixture, and give both designs for every testosterone phenotype in **Supplementary Table S3** and for every antibody lead in **Supplementary Table S4**, where the joint tests are nearly identical under the two designs.

##### *Choice of component distribution*

Because the misfit lies in the fitted density, we asked whether a more flexible component distribution would remove it. We refitted the no-shrinkage testosterone mixture with skew-t components, each with its own degrees of freedom $\nu$, by maximum likelihood on the same 399,710 participants. The skew-t mixture fitted better (BIC lower by 1,495). The female component remained effectively skew-normal ($\nu > 10^6$) and the male component had heavier tails ($\nu = 17.9$). At $\tau = 0.5$ the fitted density rose from 0.46 to 0.79 times the Stage 1 kernel density, so the misfit in the gap was reduced but not removed. Under the model design, the skew-t mixture reduced the attenuation without removing it: all-variant correlations with the sex-stratified reference were 0.94 (female) and 0.91 (male), against 0.79 and 0.77 for the skew-normal mixture; the slope of the female component on the reference at genome-wide significant variants was 0.95 (skew-normal, 0.83); and the slope of the membership effect on the GWAS of chromosomal sex was 0.76 (0.44). Under the hybrid design the two families gave the same results: all-variant correlations of 0.963 (female) and 0.927 (male), slopes at genome-wide significant variants of 1.02 for both components, and a membership slope of 0.96. This agrees with the simulations, in which the model design under-recovered membership even when the mixture was correctly specified (Supplementary Note **Table 1**): the hybrid design does not rely on the fitted density being right in the gap. We therefore kept the skew-normal mixture.

Under the hybrid design the Stage 1 kernel density cancels for membership: Stage 1 returns a distribution-function effect divided by $\hat{f}$, and the membership weight is the model's distribution-function derivative divided by the same $\hat{f}$. In further simulations (two skew-normal components with the testosterone shapes, mixing weights 0.5, 0.7 and 0.9, $N = 50,000$, 200 replicates per setting) the hybrid design recovered membership at 95–98% of the truth, with coverage 0.94–0.96, while the valley depth defined in Methods was at most 0.8. At depths of 0.93–0.95 recovery fell to 59–92%, and with no dip between the components (depth 1) it ranged from 88% to none, worst for a small minor component; the component locations were then also biased, by up to 33%. In this regime the mixture itself is poorly identified, so no weight design recovers its parameters. A data-driven kernel bandwidth (Sheather–Jones) removed the small location bias of the narrower component in continuous mixtures, but collapsed below the recording step for phenotypes recorded in coarse units (for example centimetres or integer laboratory units) and then gave meaningless quantile effects, so the Silverman bandwidth was kept.

#### Supplementary Note 3. FUT2 level shift and thresholded serostatus analyses

At the JC polyomavirus (JCV) FUT2-region lead rs681343 (**Supplementary Table S4**), G-MoQ estimated a shift in the level of both mixture components with little effect on membership. Thresholded REGENIE analyses of the same 9,145 participants, by contrast, found a much stronger association with seropositivity ($-\log_{10} P = 13.6$) than with IgG among seropositive participants (4.8). We asked whether this asymmetry is evidence of an effect specific to serostatus. The rs681343 C allele is in phase with the secretor allele of the FUT2 nonsense variant rs601338 (1000 Genomes European $r^2 = 0.996$, $D' = 1$).

##### *Where the threshold falls*

The serostatus threshold, $c = \ln 250 = 5.52$ log mean fluorescence intensity, lies at quantile level $\tau_c = 0.430$ of the JCV distribution, where the density is 99% of its peak (mode 5.67, at $\tau = 0.48$); the assay's serostatus flag and $Y > c$ agreed for 99.86% of participants. For Merkel cell polyomavirus (MCV), $\tau_c = 0.338$ and the density at the threshold is 44% of the mode, in the valley of a bimodal distribution. To first order, a genotype effect with quantile profile $\beta(u)$ changes seropositivity and the mean among seropositive participants by

$$dP(Y > c)/dg = f(c)\,\beta(\tau_c), \quad d\mu_+/dg = \bar{\beta}_+ - (\mu_+ - c)\,f(c)\,\beta(\tau_c)/(1 - \tau_c), \tag{1}$$

where $\mu_+$ is the mean antibody level above the threshold and $\bar{\beta}_+$ the average of $\beta(u)$ over quantile levels $u > \tau_c$. A pure level shift is therefore attenuated among seropositive participants, by a factor of 0.27–0.36 in JCV (empirical and analytic) and 0.55–0.6 in MCV.

##### *Simulation from the fitted mixture*

To check this without linearisation, we simulated antibody levels from the fitted mixture. Participants were assigned to components by their mixture posterior, genotypes were drawn at the observed allele frequency and component-specific effects were applied exactly, under three scenarios with the same mean effect: the G-MoQ estimates, a pure level shift and a pure membership effect (300 replicates each). Each replicate was analysed by the two thresholded regressions (Supplementary Note **Table 2**).

**Supplementary Note Table 2. Thresholded analyses predicted from the G-MoQ antibody estimates.** One row per lead variant, antigen and analysis. Wald z statistics for seropositivity and for IgG among seropositive participants: observed (REGENIE, $n = 9,145$) and simulated from the fitted mixture under the G-MoQ estimates, a pure level shift and a pure membership effect with the same mean effect (means of 300 replicates; the simulation s.d. of z is about 1). HLA, human leukocyte antigen region; JCV, JC polyomavirus; MCV, Merkel cell polyomavirus.

| Locus | Analysis | Observed | G-MoQ estimates | Pure level shift | Pure membership |
| --- | --- | ---: | ---: | ---: | ---: |
| JCV, FUT2 rs681343 | Seropositivity | −7.62 | −7.00 | −7.22 | −7.15 |
| | IgG among seropositives | −4.33 | −3.65 | −2.53 | −4.55 |
| JCV, HLA rs9271055 | Seropositivity | −13.74 | −13.62 | −13.15 | −13.61 |
| | IgG among seropositives | −9.45 | −8.64 | −4.50 | −9.87 |
| MCV, HLA rs9271055 | Seropositivity | −11.19 | −9.24 | −5.70 | −9.69 |
| | IgG among seropositives | −5.64 | −6.63 | −11.18 | −8.75 |
| MCV, FUT2 rs681343 | Seropositivity | 1.49 | 0.88 | 0.53 | 0.95 |
| | IgG among seropositives | 0.65 | 1.20 | 1.05 | 0.85 |

The simulated z statistics under the G-MoQ estimates reproduced the observed pattern for FUT2 (−7.00 for seropositivity and −3.65 for IgG among seropositive participants, against −7.62 and −4.33 observed; the observed REGENIE statistics are larger, by 9% and 19% for FUT2, partly because of its leave-one-chromosome-out adjustment) and for the HLA lead in both antigens; the MCV rows were simulated from the model-design estimates. In JCV, seropositivity cannot distinguish a shift from a change in membership (every scenario gives $z \approx -7$): the threshold sits at the mode, keeps 57% of the sample and attenuates a shift three- to four-fold among seropositive participants. IgG among seropositive participants weakly disfavours a pure shift (expected −2.53 against −4.33 observed, about 1.8 simulation s.d.) and is compatible with the G-MoQ estimates and with a membership effect, because membership and location are nearly collinear over the centre of a unimodal density. The HLA lead behaved as expected: a pure shift was rejected by IgG among seropositive participants in JCV, and by both analyses in bimodal MCV, where the threshold lies in a valley. The G-MoQ-implied seropositivity log-odds for FUT2 (−0.18 to −0.21) was close to the REGENIE estimate (Firth regression; −0.24, s.e. 0.03). The asymmetry between the thresholded analyses is therefore what a level shift predicts when the threshold sits at the mode, and is not by itself evidence of a serostatus-specific effect. Its direction agrees with previous reports that the secretor allele lowers JCV seropositivity and antibody level, that is, that non-secretors have higher levels (main text references 34 and 41).

### Supplementary Figures

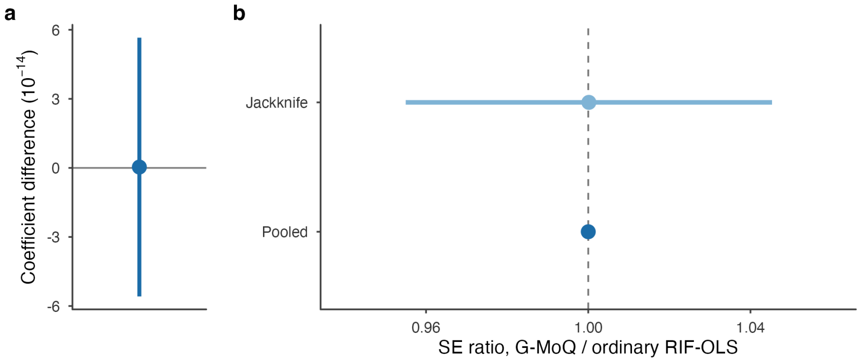


**Supplementary Figure S1. Identity of Stage 1 G-MoQ and independently fitted ordinary RIF–OLS regressions.** Simulated data on 400,000 participants; 45,000 coefficients (1,000 variants × 45 quantile levels), each fitted by G-MoQ Stage 1 and by a separate ordinary RIF–OLS regression (Methods). **a,** Difference between the G-MoQ and the ordinary RIF–OLS coefficient: point, mean over the 45,000 coefficients ($3.7 \times 10^{-16}$); bar, ±2 s.d. across coefficients (root mean square difference $2.8 \times 10^{-14}$). **b,** Ratio of the G-MoQ standard error to the ordinary RIF–OLS standard error, with the pooled covariance and with the 1,000-block jackknife: point, mean over the same 45,000 coefficients; bar, ±2 s.d. Pooled, mean 1.000003 (s.d. $1.3 \times 10^{-4}$; bar hidden by its point); jackknife, mean 1.000155 (s.d. 0.0226). The dashed line marks a ratio of 1. No statistical tests are shown. RIF–OLS, recentred influence function ordinary least squares; SE, standard error; s.d., standard deviation.

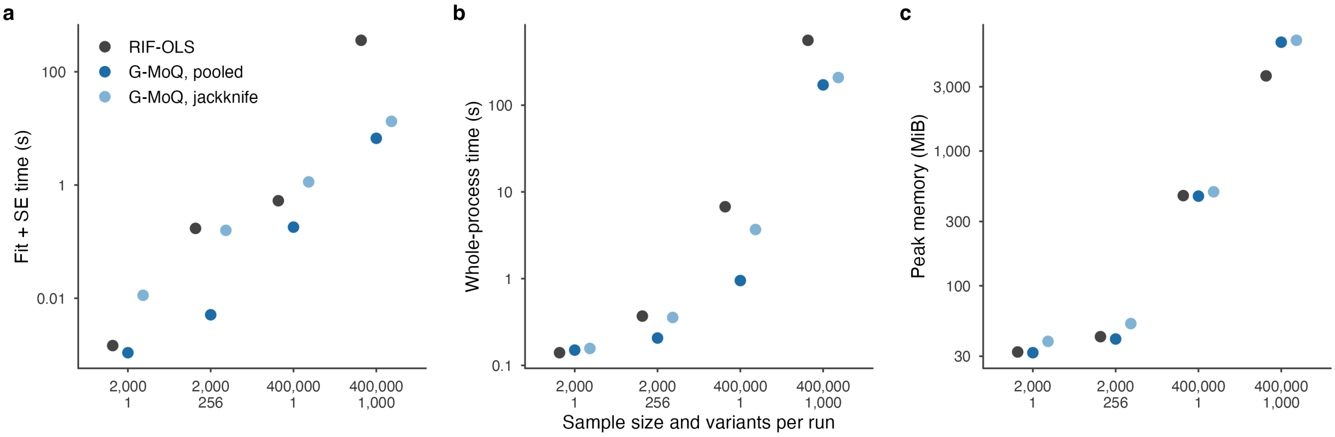


**Supplementary Figure S2. Computational cost of Stage 1 G-MoQ and ordinary RIF–OLS on matched workloads.** Four simulated workloads, each a sample size (top tick label) and a number of variants fitted in one run (bottom tick label): 2,000 participants with 1 or 256 variants, and 400,000 participants with 1 or 1,000 variants. All methods include the same dense RIF setup in whole-process time; fitting time includes residualisation, plan construction, coefficients and standard errors. BGEN decoding is not timed. Each run fits all 45 quantile levels on 1 core. Methods are ordinary RIF–OLS fitted separately at each variant with 45 responses, and G-MoQ Stage 1 with the pooled covariance or with the 1,000-block jackknife covariance (Methods). Each point is the arithmetic mean of three timing repeats of one method on one workload, on a log scale; no error bars are shown. **a,** Time to fit the coefficients and their standard errors (s). **b,** Wall time of the whole process (s). **c,** Peak resident memory (MiB). No statistical tests are shown. RIF–OLS, recentred influence function ordinary least squares; SE, standard error; MiB, mebibyte.

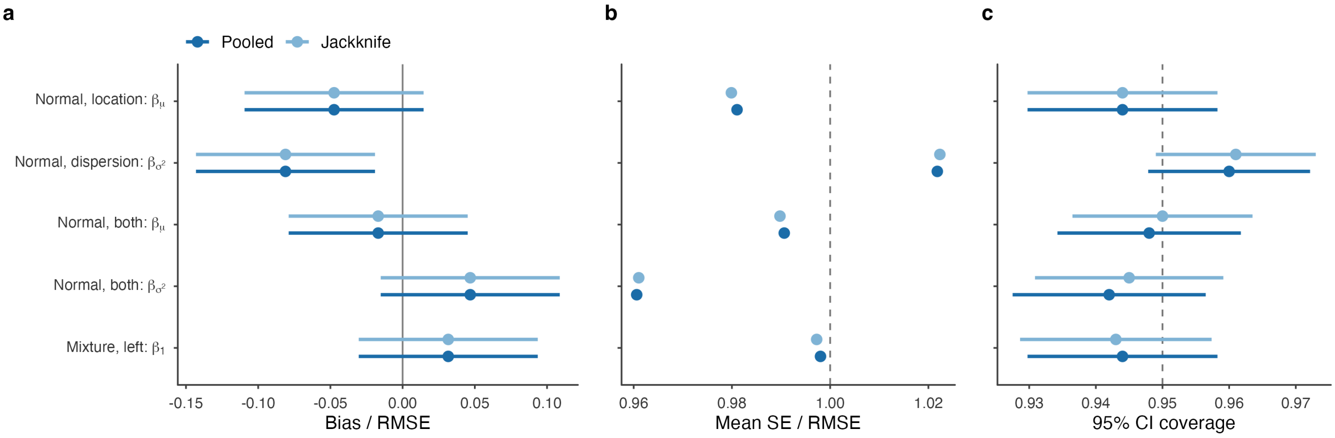


**Supplementary Figure S3. Accuracy and calibration of Stage 2 estimates against their population projection targets.** Simulated data on 400,000 participants under five scenario-parameter combinations (rows): a normal phenotype with a genetic effect on location, on dispersion or on both, with location ($\beta_{\mu}$) and dispersion ($\beta_{\sigma^2}$) estimates, and a two-component mixture with an effect on the left component ($\beta_1$). The target is the projection of the generating effect onto the model's weight columns (Methods). Each point summarizes 1,000 replicates of one row with the pooled or the 1,000-block jackknife covariance; the two share point estimates. MC interval, ±1.96 Monte Carlo standard errors. **a,** Bias as a fraction of the RMSE, with 95% MC intervals. **b,** Mean SE over the RMSE; the dashed line marks 1. **c,** Coverage of the nominal 95% confidence interval, with 95% MC intervals; the dashed line marks 0.95. No statistical tests are shown. MC, Monte Carlo; RMSE, root mean square error; SE, standard error; CI, confidence interval.

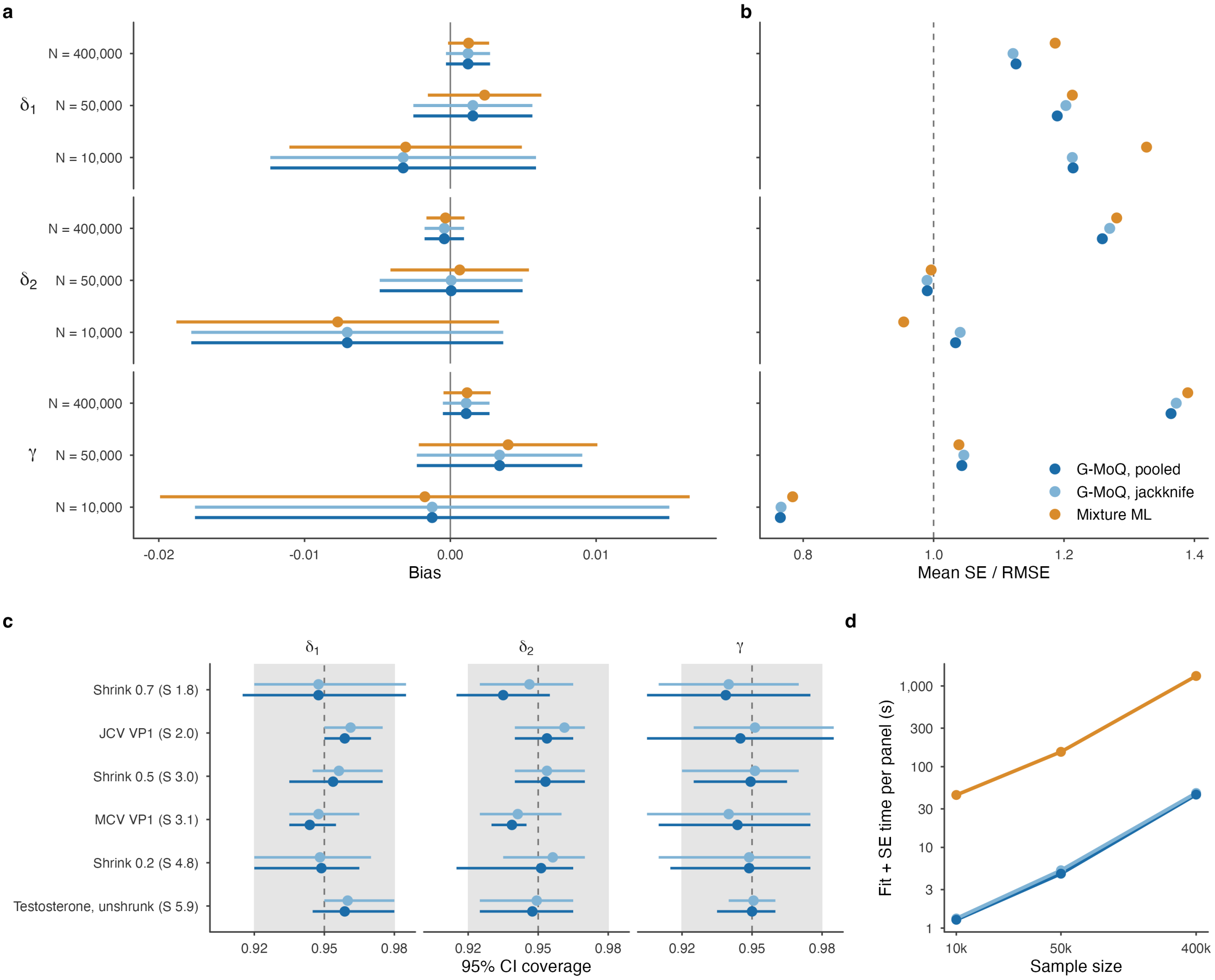


**Supplementary Figure S4. G-MoQ Stage 2 and direct mixture maximum likelihood on simulated two-component mixtures.** Parameters are the lower and upper component locations ($\delta_1$, $\delta_2$) and membership ($\gamma$), each against the method's own known truth. Signed membership bias in panel a and the corresponding Supplementary Table S2 entries use the simulation's stored lower-component log-odds convention; empirical membership effects and Supplementary Note 2 use the upper-component convention. G-MoQ with pooled or 1,000-block jackknife covariance shares point estimates (Methods). Panels a and b use the same simulated datasets at three sample sizes: 20 replicate panels of 100 variants per sample size. **a,** Bias; point, mean over the panels; error bars, 95% Monte Carlo intervals ($\pm 1.96\ \mathrm{RMSE}/\sqrt{20}$). **b,** Mean SE over the RMSE; the dashed line marks 1. **c,** Coverage of the nominal 95% confidence interval in a second simulation, by mixture design (weights fitted to the testosterone phenotype, with and without shrinkage, to JCV VP1 and to MCV VP1; S, component separation). Each design has 4 or 8 cells of sample size, minor allele frequency and effect, each of 200 replicates; point, mean over cells; bar, range over cells; grey band, $0.95 \pm 1.96$ times the median Monte Carlo standard error; dashed line, 0.95. **d,** Median time to fit one 100-variant panel with standard errors, over 3 panels per sample size: G-MoQ pooled 1.3 s against mixture maximum likelihood 45 s at 10,000 participants, and 45 s against 1,330 s at 400,000. These timings use independent null panels, a phenotype-only baseline fit for G-MoQ, and six-start direct mixture fits. No statistical tests are shown. ML, maximum likelihood; RMSE, root mean square error; SE, standard error; CI, confidence interval; JCV, JC polyomavirus; MCV, Merkel cell polyomavirus; VP1, major capsid protein VP1.

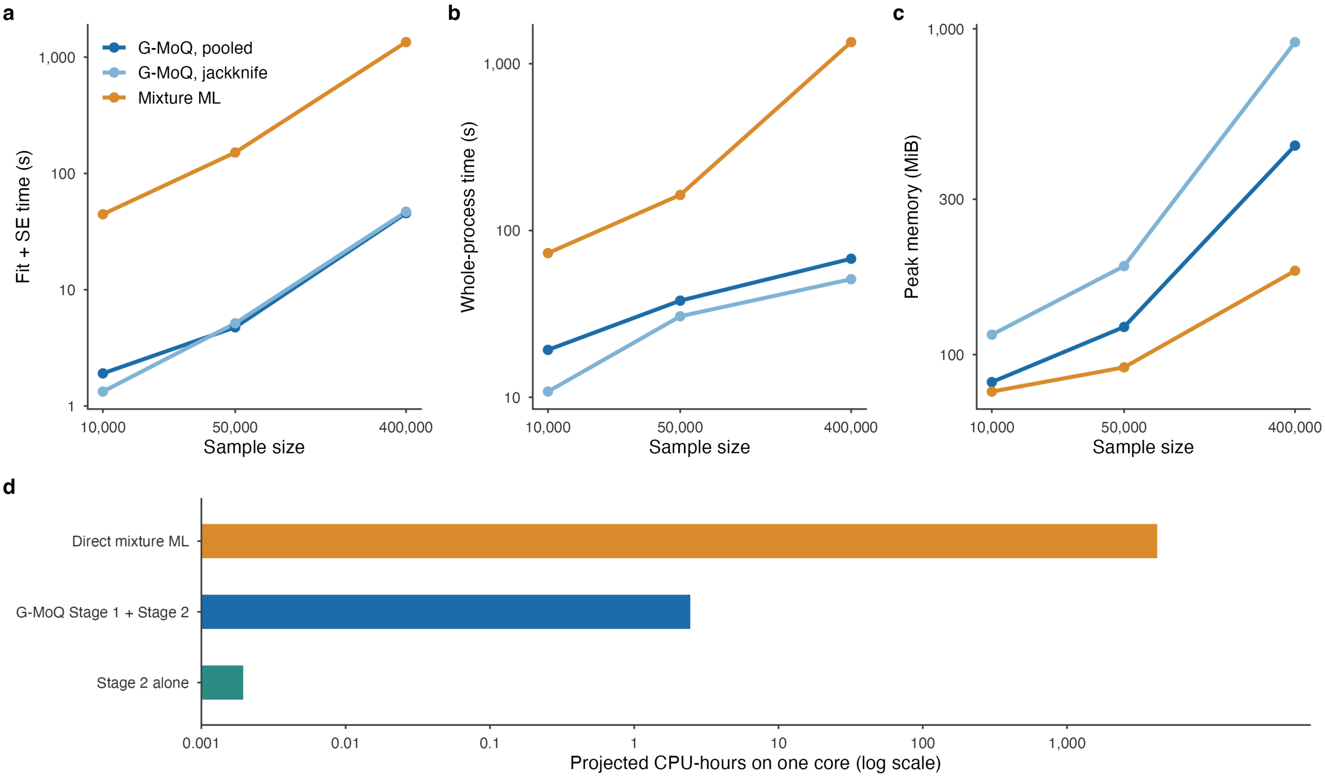


**Supplementary Figure S5. Computational cost of G-MoQ and direct mixture maximum likelihood under the two-component mixture model.** Panels a–c give the cost of one matched panel of 100 simulated variants at three sample sizes, for the whole G-MoQ pipeline with the pooled or the 1,000-block jackknife covariance and for direct mixture maximum likelihood with six starts. **a,** Time to fit the estimates and their standard errors (s). **b,** Wall time of the whole process (s). **c,** Peak resident memory (MiB). Each G-MoQ time includes the one-off baseline mixture fit, Stage 1 and Stage 2 for the panel (marginal per-variant costs, Fig. 2c). Fit time excludes startup and storage input/output; whole-process time includes them. Each point is the arithmetic mean of three timing repeats of one method at one sample size, on log axes; no error bars are shown. **d,** Implied cost of 1.2 million variants at 400,000 participants on one core, from the per-variant costs of Fig. 2c; bars start at 0.001 CPU-hours. Direct mixture maximum likelihood needs 4,219 CPU-hours; G-MoQ Stages 1 and 2, 2.45 CPU-hours (1,724 times faster); Stage 2 alone given the Stage 1 output, 7.0 s (about 2.16 million times faster). Stage 1 marginal cost is the difference between 300- and 100-variant panel times divided by 200. Stage 2 uses 100,000 columns tiled from 100 simulated variants; a separate 1.2-million-column measurement took 6.18 s. Direct mixture maximum likelihood averages five variants. One-off per-trait costs and storage input/output are excluded. No statistical tests are shown. ML, maximum likelihood; SE, standard error; MiB, mebibyte; CPU, central processing unit.

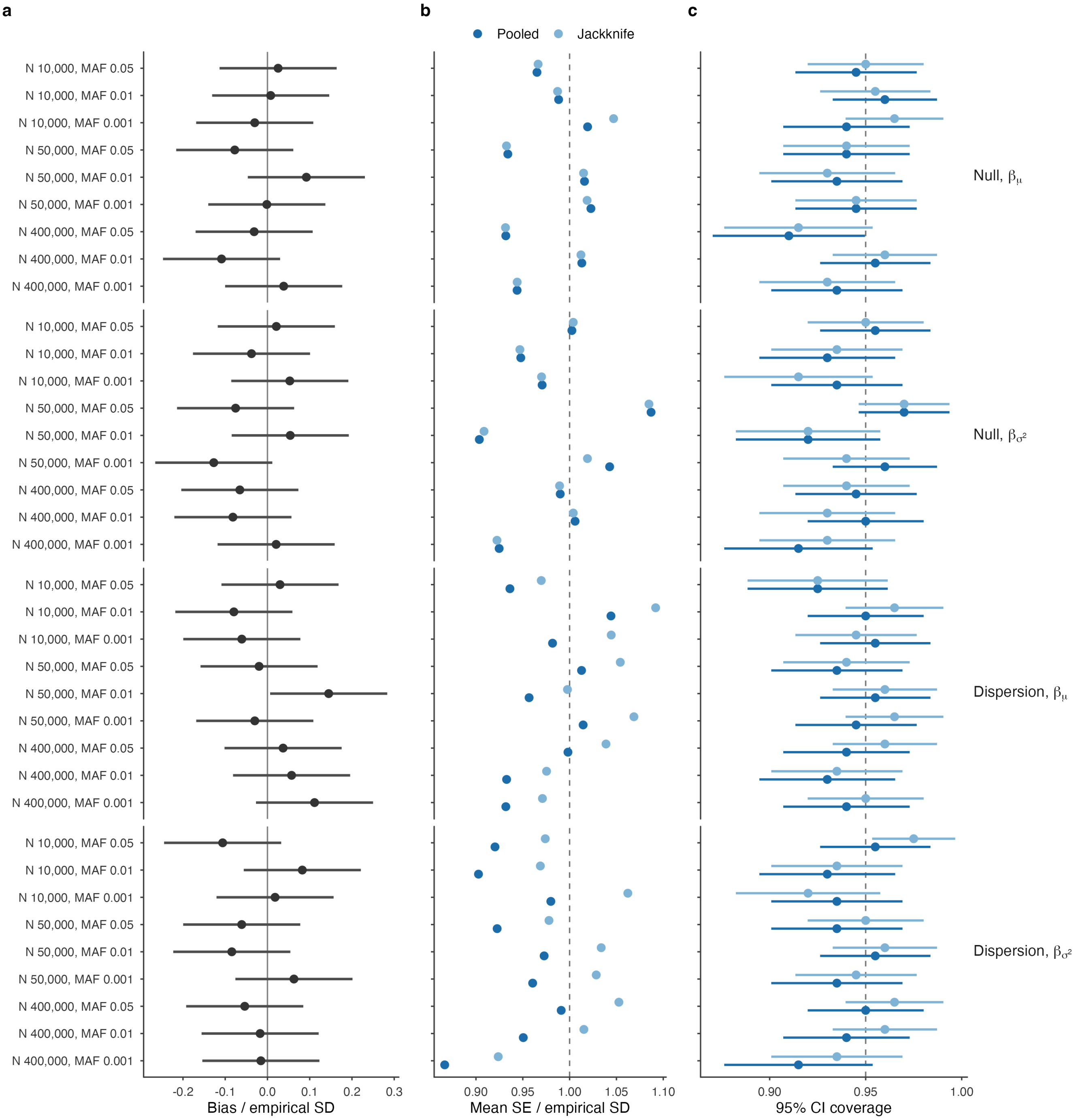


**Supplementary Figure S6. Pooled and 1,000-block jackknife covariance across sample size and minor allele frequency.** Simulated normal phenotypes with no genetic effect (Null) or a genetic effect on dispersion (Dispersion), in every combination (rows) of 10,000, 50,000 or 400,000 participants and minor allele frequency 0.05, 0.01 or 0.001; Stage 2 location ($\beta_{\mu}$) and dispersion ($\beta_{\sigma^2}$) estimates by ordinary least squares, against their population projection targets (Methods). Each point summarizes 200 replicates of one row; MC interval, ±1.96 Monte Carlo standard errors. **a,** Bias as a fraction of the empirical standard deviation of the estimates, with 95% MC intervals; pooled and jackknife share point estimates. **b,** Mean SE over the empirical standard deviation, for each covariance; the dashed line marks 1. **c,** Coverage of the nominal 95% confidence interval for each covariance, with 95% MC intervals; the dashed line marks 0.95. No statistical tests are shown. MC, Monte Carlo; SD, standard deviation; SE, standard error; CI, confidence interval; MAF, minor allele frequency.
